# The effect of scaling up a social-franchise model of daycare centers on reducing unpaid care work among women in low-income settings of Nairobi

**DOI:** 10.64898/2026.12.17.26370793

**Authors:** Timothy Abuya, Chantalle Okondo, Karungari Wachira, Vincent Otieno, Helen Okello, Francis Obare, Emma Caddy

**Author notes:** Corresponding Author: Timothy Abuya.

## Abstract

**Background:** Unpaid care work perpetuates gender and economic inequalities undermining the health and well-being of women, fueling gender gaps and limiting their economic potential. Given limited access to quality childcare services in urban informal settings, Tiny Totos Childcare Model (TTCM), a market-based, and user-centered daycare franchise model was introduced in 2014 to address the unmet need for high-quality, yet affordable childcare in Nairobi’s informal settlements. As part of enhancing the scalability of the model, we conducted implementation research to assess the effect of enhancing TTCM components in reducing and redistributing women’s unpaid care work in Nairobi’s low-income urban settings of Kenya

**Methods:** A quasi-experimental, convergent mixed-methods design to assess the effect of TTCM enhancements on reducing parent’s unpaid care work among daycare users. Qualitative data were collected through multiple approaches to understand caregiver’s experiences of the TTCM. This included, participatory learning and action forums with user groups, 19 case narratives, 7 focus group discussion, and 2 in-depth interviews to understand experiences in using TTCM and opportunities to enhance the benefits and deepen impacts. Quantitative data was collected via survey of 1320 women using TTCM-affiliated daycares conducted at baseline and end line.

**Results:** The enhancement contributed to a marginal reduction of 0.7 percentage point on time spent on unpaid care work among respondents. At baseline women spend 5.7 hours, representing 23% of women’s time in a day on unpaid care work compared with 5.0 hours at end line, representing 21% of the women’s time in a day. Over time, in two thirds of the assessments, daycares retained quality status above the threshold while another 14% indicated improvement on quality, nearly 20% of the visits, daycares remained below the quality standards or retrogressed. Overall, 82.3% of the children were on track in their developmental milestones while 62% were assessed as healthy.

**Conclusions:** The process of deepening impacts has generated positive outcome in reducing unpaid care work, improved and sustained quality of services as well as developmental milestones for children. It demonstrates that market-based social franchising is a viable leverage point for intersecting women’s labor participation with early childhood development. By refining these components, the TTCM offers a robust, replicable framework for Sub-Saharan informal urban contexts, providing a pathway toward sustainable developmental outcomes and gender equity.

## Introduction

Globally, the world is facing a hidden crisis in childcare leaving millions of children without adequate support needed, with damaging consequences (1). The heavy and unequal responsibility of care work perpetuates gender and economic inequalities undermining the health and well-being of female care workers fueling gender gaps in employment and leaving women and girls time-poor (2). Unpaid care is an invisible barrier to women maximizing their economic potential (3, 4). Women and girls devote more time than men to unpaid work, enjoying less spare time for education, leisure, self-care, paid work, and other economic activities (3). This reduces their productivity, increases labor market segmentation, and concentrates them in low-paid, precarious, part-time, informal, and home-based work (5). An estimated 40% of women worldwide cannot participate in workforce due to their domestic responsibilities, compared to 6% of men (6).

In Kenya, women spend 5-6 times more hours in unpaid care work compared with men, and fewer than 20% of working mothers receive any childcare support from relatives (7). Quality childcare services are limited for poor women working in the urban informal settings. Urbanization has brought changing work patterns increasing female employment, resulting in childcare needs for children. Many families in the low-income settings of Nairobi, are rural migrants separated from extended family support systems that would assist childcare (8, 9). They often opt for paid childcare affording cheap and low-quality childcare services (10). Prohibitive costs for women with low and irregular earnings, location of services relative to the workplace, and operating hours (11, 12), exacerbate the problem of childcare. Formalized daycare centers are unavailable in their locations, cost-prohibitive to access, or both (13). As a result, women are forced to use neighbors as babysitters or rely on the lower cost, unregulated informal childcare centers. These options are often unreliable and of poor quality with caretakers rarely trained in early childhood development, crowded, poorly lit, unventilated, and unhygienic (14). Children cared for in these settings are likely to get sick and less likely to be prepared for preschool or develop a strong foundation for lifelong learning (14, 15).

To invest in effective childcare programs, it is important to consider views of women to ensure programs support their well-being and economic empowerment to reduce existing inequalities. In response to this gap, the Tiny Totos Childcare Model (TTCM), is a market-based, and user-centered daycare franchise model that Tiny Totos-Kenya (TTK) introduced in 2014 to address the unmet need for high-quality, yet affordable childcare in Nairobi’s informal settlements. It is an innovative solution to providing affordable quality childcare and promoting women’s economic empowerment. TTCM transforms fragmented informal markets of community babysitters into standardized networks that deliver quality, self-sustaining childcare through practical user-focused approaches. The model provides informal babysitters with training, access to capital, networks and technology enabling them to improve childcare services and become profitable. It demonstrates to daycare providers the financial advantages of delivering high-quality care, an incentive for achieving standardized guidelines of care. This in turn leads to greater availability of high-quality childcare services for mothers. Details of the program elements are published separately. As part of enhancing the scalability of the TTCM, we conducted implementation research to assess the effect of enhancing TTCM components in reducing and redistributing women’s unpaid care work in Nairobi’s low-income urban settings of Kenya.

### Conceptual approach to the assessment

Given that the interventions have been implemented over time, we adopted the scaling science approach described as either scaling up, out or deep (16). Scaling up refers to increasing access to existing care-related services among target users, including reaching previously underserved segments, and understanding their needs. Scaling out means increasing the provision of care services through replication and reproduction of a model to a new setting. Scaling deep means entrenching the positive impacts of care services among existing users and ensuring successful approaches for sustainability or working with key stakeholders to institutionalize a model building upon past success. It also means bundling successful intervention with complementary interventions to enhance positive care impacts (16). We adopted scaling deep for this study, operationalized using the four scaling science principles-justification, optimal scale, coordination and dynamic evaluation to co-create refinements of the TTCM.

To operationalize the principle of justification, enhancements were rolled out through a continuous process of adapting changes in response to data and learning generated through implementation. We justified impacts that needed to scale from those that were perceived beneficial to users via a co-creation process collected through the dynamic evaluation process (17). The second principle is optimal scale, defined as more is not necessarily better, and that scaling produces a collection of impacts. Impact at optimal scale balances dimensions of magnitude, variety, equity, and sustainability. Determining optimal scale requires ongoing considerations of the trade-offs between magnitude, sustainability, equity, and variety of impacts. Considering different perspectives and setting out a process to determine optimal scale that stakeholders endorse is key to successfully scaling impact. We weaved this principle through tracking program data to assess utilization patterns and collected cost data to inform decisions of sustainability. Coordination principle recognizes that scaling occurs in complex systems. Complexity requires a flexible scaling process connecting an evolving set of actors to the process. Coordination calls for a need to plan and adapt for many actors involved in bringing impact to scale. We incorporated intentional stakeholder engagement throughout the process of feedback on the model and made learning available to users and practitioners through periodic learning cycles while implementing the enhancements. Finally, dynamic evaluation principle identifies that scaling generates dynamic change necessitating dynamic evaluation. It uses a collection of tailored learning strategies to examine how scaling transforms a holistic concept of impacts. It goes beyond asking whether impact was achieved at a certain date, and instead asks how, why, under what conditions the impact was achieved, and how this might change over time and place (17). This principle was operationalized through continuous engagement of stakeholders in reviewing program evidence and using it for adaptive learning and iteratively adjusting the TTCM components for maximum impact.

The effect of scaling deep was defined using four intermediate outcomes clustered around four key domains. Domain 1 and 2 focusses on the effects at daycare level with the beneficiary being the daycare manager and the user. **Domain 1: Quality-***Improved quality childcare services***-**our assumption was that the enhancement of TTCM will improve quality of services in TTK-affiliated daycares. We measured this through using historical data by presenting the percentage of assessments where daycares adhered to set quality standards. **Domain 2:** *Improved business outcomes*. We anticipated that TTK-affiliated daycares consistently offer high-quality childcare services at the same cost and this will attract new families and increase usage among existing ones. We measured this through the percentage of daycares recording increased frequency of use and average income for the daycare over time.

Domain 3 and 4 focus on the effect at user level measured at child and parent level. **Domain 3:** *Improved child outcomes***-**Increased frequency of use by new and existing clients was expected to contribute to multiple outcomes, including improved achievement of developmental milestones for children who attend TTK-affiliated daycares. We measured this through the percentage of children meeting developmental milestones for age and nutritional status, measured by the percentage of children who are stunted **Domain 4:** *Improved user engagement and income for parents***-**Given increased frequency of use, we anticipated female caregivers with children attending TTK-affiliated daycares will have more time to participate in economic activities, which will boost their family income and increase their ability to meet their children’s basic needs. This was expected to positively impact unpaid childcare roles. We measured this through the percentage of female caregivers who report reduced unpaid care work and increased time to participate in income-generating activities.

### Enhancements of the TTCM

Enhancement of the model was done through synthesis of formative data, consultative forums with users, daycare managers and other actors in the ecosystem. Co-creation with parents identified improvements needed in food and nutrition component of the program, facility environment in terms of hygiene, safety and safeguarding. Among the program team, loyalty points; deep diving training; scouting; communication with managers, were identified as crucial areas of optimization. For daycare managers, loyalty points; loan repayment; bootcamp, deep dive and communication with parents were the top areas of enhancements identified. A summary of optimization areas implemented are presented in Table 1. In addition, a series of capacity development activities were implemented to address the gaps identified among daycare managers and board members. These elements are published separately.

**Table 1:** Identified areas of optimization.

| **Gaps** | **Suggested areas of enhancements identified** | **Enhancement activities implemented** |
|---|---|---|
| **Element 1: Communication processes and optimizing existing channels and platforms to enhance messaging** |  |  |
| Gap 1: Limited reach and fragmented communication with parents, managers<br>Gap 2: Limited visibility of childcare entrepreneurs in the network and inconsistent communication practices across the network<br>Gap 3: Parents and managers experienced challenges using digital tools | Optimizing messaging functions by:<br>-Enhancing communication and feedback on progress of child to parents<br>-Enhancing messaging for different client types to ensure retention of clients in the network<br>- Enhancing use of various platform to make it more exciting for continuous community building and learning | -Expanded social media presence using various platforms and increased production of videos, stories, reels, and visual content- via expanded WhatsApp and SMS communication, created additional WhatsApp groups, introduced WhatsApp challenges, diversified content from text-only messages to photos and videos, and strengthened data-driven communication through engagement tracking and feedback analysis.<br>-Developed communication playbooks, scripts, standard letters, SMS templates, and guidance for field teams<br>- Revamped the parent and manager apps, simplified user journeys, introduced a lightweight parent app and USSD access, improved usability, and conducted additional training on app use |
| Gap 4: Managers needed more support to meet quality requirements and engage parents | Better communication on quality requirements and child safety needs | Created dedicated probation WhatsApp groups, targeted coaching and communications, and additional support for child safety documentation and parent engagement activities. |
| **Element 2: Enhance a sustainable intrinsic incentive structure and knowledge to maintain network health** |  |  |
| Gap 1: Low redemption and engagement with the Loyalty Points system and the loan structure | -Better packaging and communication of pricing structure for various users<br>-Communication on the loan structure and optimizing payment schedule that fit the economic context (targeted to child care and associated needs that reduce unpaid care work)<br>-Enhance the loyalty points to support the payment system better for clients as well as managers who would use that to improve and sustain quality needed | Increased awareness campaigns, integrated loyalty messaging into engagement activities, improved app functionality, and introduced USSD redemption |
| Gap 2: Enhancing partnerships between day care manager and users evidenced by low attendance and participation in parent engagement activities | -Parents meetings- making these meetings effective and ensure parents attend<br>-Strengthen managers ability to ran the meetings sustainably<br>-Enhance feedback mechanism between parents and managers<br>-Maintaining standards of service sustainably and communicating the standards to parents | Redesigned parent meeting formats, co-created agendas with daycare managers, increased support for meeting facilitation, and strengthened follow-up communication. |
| Gap 3: Limited local ownership and reliance on Tiny Totos staff to solve issues and the need for long-term sustainability and a stronger collective voice for childcare providers | Supporting the development of a daycare association through the Board of managers structure and leadership development activities | Established and strengthened the Board of Managers, provided leadership training and mentorship, delegated responsibilities for mobilization, issue resolution, parent engagement, and communication. |
| Gap 2: Hygiene concerns identified through parent feedback | -Explore how to bridge the knowledge gaps of new entrants (users and managers) without straining the system in place for engagement | Implemented a targeted hygiene communications campaign, promoted handwashing practices, encouraged |

## Materials and Methods

We used participatory implementation research to enhance the TTCM, for women and families with children in TTK-affiliated daycares. To assess the effect of these enhancements, we used a quasi-experimental design utilizing convergent mixed methods research to assess the effect of enhancing TTCM on reducing parent’s unpaid care work among daycare users. Data were collected before and after the enhancements were made with an internal comparison group classified as short stay or long stay in the program. At baseline nine months was used as cut off period with users who had used daycare for nine months prior to the baseline survey considered as short stay while those using more than nine months were considered long stay. At end line to take account of one year implementation period of enhancement, the cut off period was 18 months into the program considered as long stay and below 18 months were considered short stay.

Qualitative data were collected through multiple approaches to understand caregiver’s experiences of the TTCM. Firstly, participatory learning and action forums with different user groups were conducted through three learning cycles. Reflections collected using structured co-creation and ideation process were used for program improvement. Two, program data TTK collects was synthesized to track trends and changes in various outcomes observed over time on service quality, business outcomes, daycare retention, and child health and development outcomes (Domain 1-3). The third data source was a mix of qualitative data collection methods, including case narratives (CNs), focus group discussion (FGDs), and in-depth interviews (IDIs) to understand experiences in using daycares, perceptions of TTCM components, benefits of using the daycares, opportunities to enhance the benefits and deepen impacts of the TTCM, and challenges they face in using or managing the daycares.

### Study sites

The study was implemented in Nairobi and Kajiado counties in Kenya. Nairobi is the capital city in Kenya with a population of 4,397,073 while Kajiado County is south of Nairobi with a population of 1,117,840. In the urban informal settings of Nairobi, women spend about five hours per day on primary care activities and over 11 hours per day on care when accounting for multi-tasking. Most men, however, spend only 2.9 hours daily on domestic tasks. Data was collected at the formative stage conducted between November and December 2024 while end line were conducted between March and April 2026.

### User Survey

The user survey was conducted at baseline and end line targeting women and caregivers aged 18-49 years whose children use TTCM-affiliated day cares. Users were randomly identified from the existing user data base that TTK manages. The inclusion criterion were women who use any of the TTCM affiliated daycares and resides in the locality six months preceding the survey. The primary indicators for assessment were reduced time spent on unpaid childcare. Women were randomly selected from the database of 4,790 daycare users using: Frequent users (>=15 days a month); Infrequent (>5<15 days a month) and drop-ins (<=4 days a month). Sample size determination assumed that both exposure and outcome variables are dichotomous, with 50% in the short stay and 60% in the long stay having a positive outcome. The sample size calculation was based on ability to detect 10 percentage point difference in two proportions at 95% confidence level and 80% power. As the distribution of exposure was unknown, it was assumed that 50% of children whose mothers use TTCM day care centres (long stay) will have positive outcomes over a 12-month period. Sample size determination considered 20% non-response and a design effect of 2.0 to account for clustering effects for mothers using the same daycare centres. In addition, it was assumed that women who are long stay account for about 30% of women using TTCM daycare centres, so the sample size was adjusted by multiplying by 1.3 to obtain an overall sample size of 1,320.

Baseline virtual interviews were conducted over four weeks between May/June 2025 and March/April 2026 for end line. For each randomly selected mother who is a user, the trained research team briefly introduced the study, the eligible user was interviewed virtually after obtaining informed consent. The interviews captured information on women’s background characteristics (such as age, education, marital status, household assets and amenities), time use and time spent on unpaid childcare in the last 12 months and the primary reason(s), support she gets for childcare-from where and whom, their perception, knowledge and practices regarding gender-equitable childcare among others. For users whose phone numbers do not go through in the initial calls, at least four call backs were made in subsequent times before replacing them. Information was captured using electronic gadgets based on the Android mobile operating system.

### Focus Group Discussions

During end line, we purposively sampled caregivers, mothers and or legal guardians of children who attend TTK affiliated day cares and managers of day cares. We conducted seven FGDs (five in Nairobi and two in Kajiado). One set of FGDs was conducted with parents (n=5) whose children are enrolled in TTK affiliated daycares, another set (n=2) was conducted with managers who are Board of Managers (BOM) members who advocate for managers in the TTK network. Their inclusion was meant to explore their experience with capacity building efforts to help managers run successful daycares. We worked closely with TTK field staff to introduce the study to daycare users and managers. Parents FGDs were conducted as part of parent’s meetings at the daycare centers while FGDs with managers was conducted at a neutral place prior to a BOM training with TTK. We collected data on their experiences of using daycares, areas of improvement and program enhancements observed over time. The FGDs also focused on gender dynamics in childcare and generated feedback on the TTCM’s effectiveness and success in achieving the desired outcomes. Enumerators with experience in qualitative methods were trained by the study team on the protocol, research ethics, how to interact, build trust and be compassionate with users. Semi-structured interview guides were prepared in English, translated into Kiswahili. The interviews lasted between 60 and 90 minutes and were audio-recorded with the consent of the participants.

### Case Narratives with Caregivers

Parents were recruited for CNs based on 3 criteria: frequent users; part time users and drop in users to understand what barriers they face in using the daycare centres. We conducted a total of 19 CNs with parents during the formative stage and nine CNs at end line. Topics for all respondents included their experience of the daycares and ways to improve it, which aspects of the daycare should be improved including partnerships between daycare managers and parents, and how to deepen impacts of the daycare model. At end line participants were asked to discuss changes they observed in the last year during implementation of scaling deep of the TTCM. Daycare managers were also recruited purposively to identify managers from high and low scoring performing zones within the TTK platform. We conducted a total of eight CNs with managers at the formative stage and eight CNs at end line. Topics included experiences of running a daycare and what needs to be improved, how to build better partnerships between managers and users, and how to deepen impacts of the daycare model. Similarly, to parents, daycare managers were asked to reflect on changes they observed over the changes made on the TTCM.

### In depth interviews

IDI were identified at end line for interviews based on their perceived influence or insights on the childcare ecosystem. Two informants responsible for child protection in Nairobi County and at the sub-county level were interviewed. The interviews focused on the perceived effect of an enhanced TTCM, changes resulting from the enhanced TTCM and views on fidelity of implementing the model and lessons that can be replicated elsewhere and partnerships. All interviews were audio-recorded with the consent of the participants.

### Participatory learning and action forums

A co-design workshop was conducted in February 2025 to identify opportunities for enhancing and scaling deep the impacts of the model and its effect in reducing unpaid care work. The two phased co-design workshop aimed at validating the formative research findings around experience of using daycare as well as areas of improvement. We generated insights to deepen impacts being realized. The first meeting was with 22 program team members and the second one was a meeting with 51 parents and 22 daycare managers. In each workshop, the formative results were presented, discussed in detail in groups with the aim of validating the data and eliciting any additional insights omitted during the data collection activity. The second part of the workshop for both groups identified program elements that work best, those that require improvement and how to implement the improvements. The group work combined use of nominal group technique post discussions that allowed participants to rank the top six elements that need improvement. This data complemented findings collected from the qualitative data and used to enhance the TTCM.

### Synthesis of program data

In addition to the qualitative data collection, secondary analysis of program data was conducted to examine patterns of use of daycares and the key outcomes at child level. Data collected routinely through the TTK platforms was accessed, cleaned and analyzed to describe frequency of use of daycares, growth monitoring outcomes, learning and social outcomes. Further analysis examined the relationship between exposure to the program elements defined by the period daycare has been in the franchise, average days used by users per month with various outcomes. At base line, the analysis examined patterns used to provide insights for the co-creation workshop. At end line, analysis described the status of key outcomes over time.

### Data analysis

All data were submitted to a centralized location for synthesis and storage. All audio-recorded interviews were transcribed verbatim, and Kiswahili transcripts were translated into English. Thematic analysis was conducted with the initial annotation of transcripts, and field notes both at formative and end line. An initial coding framework was developed by four members of the research team and refined through cross checking of codes on an initial subset of transcripts. Transcripts were exported into Nvivo 12 (QSR International) software with any identifiers redacted. Two members of the team coded the data at formative stage, and another two members coded the data at end line using open coding and progressive categorization of issues. Given different individuals coded transcripts at different times, the researchers conducted a coding comparison to understand similarities and differences between the individuals, at end line and when the merged datasets had a high-level agreement at 71% meaning they were interpreting the codes in a similar way. The coded data then went through a process of charting to summarize key themes and concepts including references and quotations. Charts enabled the team to compare themes across different users as well as to explore similarities and differences in parent and manager experiences.

Descriptive analysis of program data entailed frequencies and percentages of different outcomes presented in tables and graphs to illustrate patterns of use. Further analysis of key outcome variables was conducted using random effects model with the outcomes as binary variables. The analysis used the last observations given repeated assessments done per child. Results are presented as adjusted odds ratios (OR). For quality scores, a multinomial regression model was used to determine the extent tin which day care maintained their levels of quality over time. Descriptive analysis of survey data entailed frequencies and percentages of different outcomes presented in tables and graphs to illustrate various outcomes of interest. Further analysis of key outcome variables was conducted using logistic regression analysis to examine associations between key outcomes and various characteristics of users. The association between time spent on unpaid care work and various covariates was examined using linear regression models controlling for clustering at zonal level. Results are presented as adjusted odds ratios (OR) or incident rate ratios (IRR). The analysis compares short and long stay using difference in difference analysis.

## Results

### Effect on quality of childcare services

Findings for Domain 1 is based on the analysis of program data collected using site assessment tools. The site assessment is conducted four times within the first three months for all new day cares before confirming partnership, one more assessment within the calendar year the day care joins the network. For older day cares they are assessed twice within a calendar year. The key indicator is the percentage of assessments where daycares adhered to set quality standards. Three key indicators were generated from the analysis. One is the proportion of visits where the daycare was classified as meeting the required quality scores (above threshold) over time retaining what was categorized as green status. Two was the proportion of visits where daycares improved meaning they moved from a score of Red-Amber (below threshold); Amber to Green or from Red to Green. The third was retrogressed meaning daycares that remained either red, amber or retrogressed from amber-red. From a total of 2,991 assessments done, 1983 (66.3%) of the assessments, daycares retained quality status of green over time, meaning on average two thirds of the visits, they adhered to quality standards. About 14% (414 assessments), daycare improved their quality over time. In 594 assessments 19.9% remained below the quality standards or retrogressed. Logistics regression analysis shows key drivers behind these outcomes-Table 2. First, experience in the program and provider education are significant predictors of retaining green status. Daycares with more experience in the program are significantly more likely to retain their green quality status (above threshold) compared to brand-new facilities. Facilities in the program for 1–5 months and 6–11 months are more than 2.2 times likely to retain green status (RR = 2.26 and 2.27, respectively, p < 0.001). While this positive effect decreases slightly over time, even older facilities in the program for 24–126 months remain 1.75 times more likely to maintain green status than new ones (p = 0.006). Higher education is another driver of retaining quality daycare services. Among daycares that retained green status over time, managers with primary education are 37% less likely to retain their green quality status compared to those with tertiary education (RR = 0.63, p = 0.044). Among those that improved, data shows that managers with a primary education are 26% less likely to improve their quality scores over time compared to those with tertiary education (RR = 0.74, p = 0.018). This means that the longer you are in the program the higher the chances that you retain the desired quality while the higher the education level, the higher the chances of gaining green status compared to daycares with providers who have lower education.

**Table 2:** Relationship between Quality scores and day care features.

|  | **Relative Risk Ratio** |  |  |  |
| **Outcome** | **RR** | **95 % CI** |  | **P value** |
| **Base model: Ref: Retrogressed** |  | **Lower** | **Upper** |  |
|---|---|---|---|---|
| Retained quality status (Green) | 3.33 | 2.8 | 3.7 | <0.001 |
| Improved | 0.69 | 0.63 | 0.76 | <0.001 |
| Retained Quality above threshold: Remained green |  |  |  |  |
| **Period in program: Ref New** |  |  |  |  |
| 1-5 months | 2.26 | 1.65 | 3.08 | <0.001 |
| 6-11 months | 2.27 | 1.54 | 3.36 | <0.001 |
| 12-23 months | 1.77 | 1.23 | 2.55 | 0.002 |
| 24-126 months | 1.75 | 1.17 | 2.6 | 0.006 |
| **Education levels: Ref: Tertiary** |  |  |  |  |
| Primary | 0.63 | 0.40 | 0.98 | 0.044 |
| Secondary | 0.76 | 0.53 | 1.11 | 0.170 |
| Unknown | 0.92 | 0.59 | 1.42 | 0.707 |
| **Improved day cares** |  |  |  |  |
| **Period in program: Ref new** |  |  |  |  |
| 1-5 months | 0.87 | 0.63 | 1.21 | 0.413 |
| 6-11 months | 0.89 | 0.65 | 1.25 | 0.532 |
| 12-23 months | 0.64 | 1.23 | 0.47 | 0.870 |
| 24-126 months | 0.74 | 0.55 | 1.01 | 0.061 |
| **Education levels: Ref: Tertiary** |  |  |  |  |
| Primary | 0.74 | 0.59 | 0.95 | 0.018 |
| Secondary | 0.85 | 0.67 | 1.08 | 0.208 |
| Unknown | 0.76 | 0.59 | 1.00 | 0.051 |

### Effect on business outcomes

Key outcome for domain 2 is measured using two key indicators. The first is the percentage of daycares recording increased frequency of use and the second is the average income for daycares over time. In terms of income-Figure 1, daycares that have been in the program for 0–3 months had the highest fluctuation in terms of income from $160 in 2017, peaking at $226 in 2018, dropping to its lowest full-year level of $95 in 2020, with a moderate recovery to $129 by 2025. Those that are in the program between 4–6 months experienced income starting at $205 in 2018, earnings peaked at $222 in 2019 before experiencing a downward trend to $112 in 2021. There was a temporary rebound to $181 in 2022, followed by a steady, minor decline to $117 in 2025. Those that are in the program between 7–12 months started with a high of $292 in 2018, fell to $114 in 2020, spiked back up to $212 in 2022, and eventually stabilized in the $125–$144 range between 2023 and 2025. Those in the program for 13–18 months, shows relatively higher income stability than short term cohorts. This group peaked at **$**292 in 2019. After a decline to $153 in 2020, it maintained a steady range between $148 and $170 from 2021 through 2025. The longest tenure cohort in the program for over 18 months, consistently generated the highest overall earnings, peaking at $375 in 2019. After dropping to $162 in 2020, it recovered to $197 in 2022 and showed strong upward momentum by 2025 ($181) and the first half of 2026 ($211).

**Figure 1.**
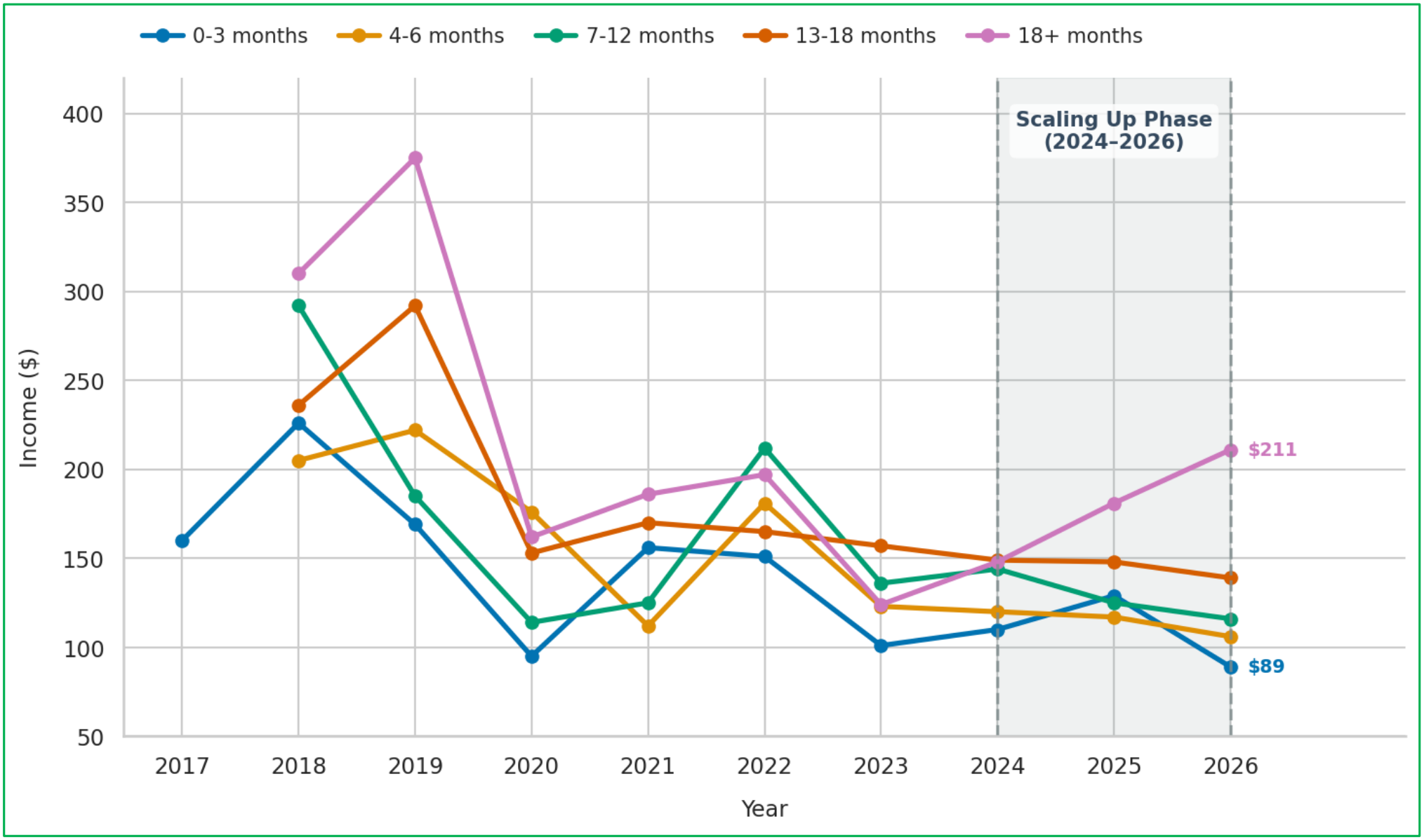
Average income trends for all day cares

This data reflects four key messages. First, across almost all periods in the program, peak earnings were achieved in either 2018 or 2019. Two there was a 2020 downturn where each cohort experienced a sharp drop in earnings, coinciding with the COVID-19 pandemic with depressed income and economic activities. The third message is that there was a 2022 bounce back which served as a significant recovery year for almost all cohorts. Finally, daycares that have been in the program longer (18+ months) almost always out-earned cohorts with shorter program durations. This is despite the 2026 figures only reflecting January to June. For example, the 18+ months cohort already achieved $211 in just six months, which is their highest level since 2019.

Improved income observed between 2025 and 2026 were attributed to increased managerial confidence and financial literacy and adoption of corporate-style tools such as budgeting, checklists, and workplace policies which elevate their businesses. Managers learned to separate personal funds from business profit, utilize budgeting tools, and implement formal workplace policies. Daycares transitioned from “just daycares” to recognized institutions with professional standards and peer mentorship systems: *“Initially… we used to take them just as daycares, but for now I view it as an institution, a big one for that matter… we have strict rules… we have made our daycare standard”*. Another highlighted the new business discipline: *“Through the COWE training, we are able to separate our money. We know that this is our expenses, this is cash in, and this is our profit”*. Manager.

Business income could also be a result of improved utilization trends, measured through the percentage of daycares recording increased frequency of use over time. Daycares that have been in the program for 0–3 months indicate stable utilization profile for part time users over the decade, with frequent utilization peaking at 46% between 2019 and 2021. Drop-ins finish the ten-year period at 29%, reflecting highly consistent use-Figure 2-Panel 1. For daycares that have been in the program between 4-6 months, -Panel 2, use is dominated by frequent utilization, which reached a peak of 65% in 2019, but experienced a sharp dip to 41% in 2023 and stabilized at 44% by 2026. Part-time use remains steady, between 28% and 32% throughout the entire period. Panel 3 illustrates use among day care in the program between 7–12 months. Among this cohort, frequent utilization peaked in 2019 and 2021 at 65% before dipping at 40% in 2024 and rebounding slightly to 44% in 2026. Drop-ins spiked to 28% in 2024 before settling at 24% during the final two years. Panel 4 shows use among the cohort of daycares in the partnership for 13-18 months. From 2018, this cohort saw frequent utilization reach a peak of 66% in 2021, with a significant contraction to 39% in 2024, and a recovery to 50% by 2026. Drop-ins peaked at 30% in 2024 before stabilizing at 23% during the scale deep phase. Panel 5 which represent a cohort of day cares above 18+ months, displays the most dramatic shift during the scaling deep period (2024–2026). There was a rebound of frequent utilization rates from 46% in 2024 to end at a decade-high 67% in 2026, while drop-ins plummeted from 25% down to just 10% in 2026, demonstrating the deepest gains among all groups.

**Figure 2:**
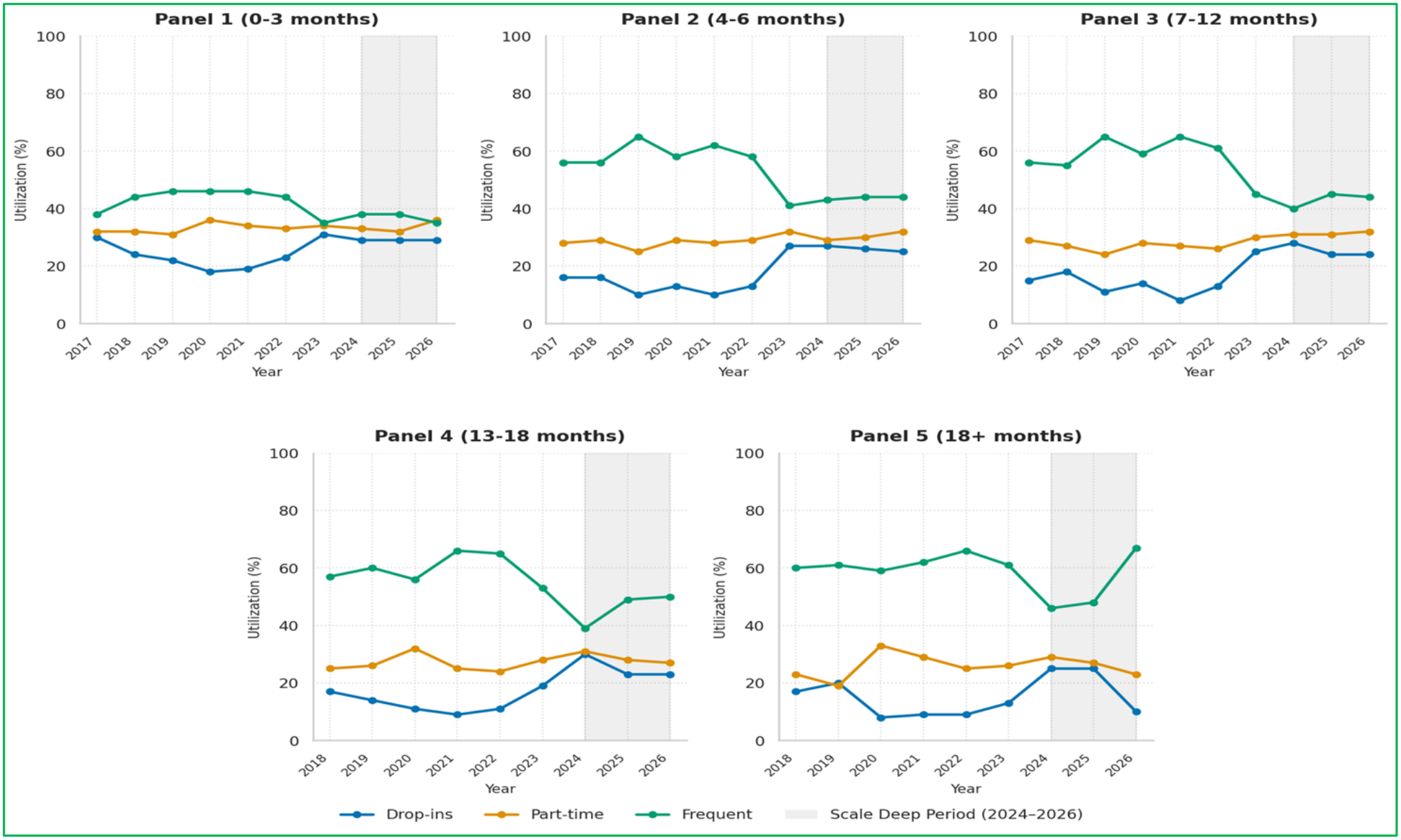
Utilization rates by cohort

Qualitative data suggest that utilization pattern is influenced by economic instability, household dynamics, and logistical misalignments between work schedules and daycare operations. Firstly, economic instability is exhibited by financial constraints described in two ways. Respondents noted that the most significant barrier is the inability to afford daily fees, especially when parents must choose between childcare and basic survival needs like food or rent. This is driven by low wages and unemployment making the cost of daycare a prohibitive expense for families as was opined by a respondent: *“There is a difficulty, you get a parent who has a low salary and struggle to pay for the daycare… they get to a dilemma of either to pay for daycare or pay rent and buy food**”** Manager*

The cost issues are further exacerbated by situations of a single parent with competing household costs. Survey data suggest that one in four women interviewed were single mothers, who face a “*double burden*” where they must manage all household expenses, with a delicate balance of needs. The cumulative cost of feeding multiple children and paying for school fees often outweighs the perceived benefit of daycare for a single child. *“…She is single and she cannot afford paying the day-care fee at the same time buying food for the other children in the house… they feel that instead of paying me that 100 for fee, she would rather buy food with that money***”.** *Manager*

The second way in which economic instability is described is where use generates debts and financial embarrassment associated with mothers with arrears in daycare payment. The psychological barrier makes mothers stop using services because they feel ashamed of owing arrears. Fear of being a “burden” to the daycare manager leads to the withdrawal of children once a parent falls behind on payments as illustrated: “*The parent becomes embarrassed and leaves the daycare because she is embarrassed to continue bringing their child to the daycare and is wondering whether I will still accommodate them*”. *Manager*

In terms of household dynamics and caregiving structures, the presence of other family members or older siblings frequently replaces the need for daycare, particularly during school holidays. Families utilize “free” internal labor, such as older children home from school, to save on daycare costs. This coping mechanism is a cost cutting strategy. *“I bring one child. And I do not bring them when my other children are at home**…** when the schools are opened and the children are at school, that is when I bring them here**”.** Parent.* Finally, logistical and operational limitations linked with inflexible opening hours and the physical condition of the daycare deter optimal use. Many daycares do not operate on Sundays or during late-night shifts, which are common for low-income workers. In some cases, parents choose to spend limited funds on technology or home entertainment rather than formal childcare. Some parents prefer to “lock” children inside with entertainment like WiFi or TV to save the daily fee, unaware of the developmental or safety risks.

### Effect on child outcomes

This outcome was measured through the percentage of children meeting developmental milestones for age and nutritional status, measured by the percentage of children who are stunted. In terms of developmental milestones, data is derived from analysis of CREDI data from the most recent participant observation assuming independence of observations. Table 3 shows that there is statistically significant difference between user groups in the overall developmental status of children (p = 0.050). Part-time users perform the best, with 83.5% being on track followed by drop-in users 81.8% , while frequent users have the lowest on-track rate at 81.4%. Specific assessment for each construct shows that there are no statistically significant differences between daycare usage type (p =0.578) in terms of cognitive status. 86% of children were considered on track consistently across all user type. In terms of language status, there were also no statistically significant differences in language development across user groups (p =0.009). Part-time users lead with 87.4% of children being on track, followed by drop-in users at 85.1%. Interestingly, the least on track children were from the frequent user category of 34.3%. Motor development rates are very closely aligned among all user group with groups with no statistically significant differences. 88% of part-time users were on track, followed by frequent users at 87.1% and drop-in users at 86.9%. In terms of social emotional status, part-time users show the highest on-track rate at 89.1% followed by drop-in users at 88.3% and frequent users at 87.5% with no differences between the groups (p = 0.082)

**Table 3:** Developmental Milestones by user type.

|  | Drop in |  | Part time |  | Frequent |  | Total |  | P value |
|---|---|---|---|---|---|---|---|---|---|
| **Cognitive status** | 1310 | (%) | 3510 | (%) | 3928 | (%) | 8748 | (%) |  |
| Off track | 198 | (15.1) | 490 | (14.0) | 568 | (14.5) | 1256 | (14.4) | 0.578 |
| On track | 1112 | (84.9) | 3020 | (86.0) | 3360 | (85.5) | 7492 | (85.6) |  |
| **Language status** |  |  |  |  |  |  |  |  |  |
| Off track | 195 | (14.9) | 441 | (12.6) | 585 | (6.0) | 1221 | (14.0) |  |
| On track | 1115 | (85.1) | 3069 | (87.4) | 3342 | (34.3) | 7526 | (86.0) | 0.009 |
| **Motor status** |  |  |  |  |  |  |  |  |  |
| Off track | 172 | (13.1) | 436 | (12.4) | 508 | (12.9) | 1116 | (12.8) |  |
| On track | 1138 | (86.9) | 3074 | (87.6) | 3420 | (87.1) | 7632 | (87.2) | 0.731 |
| **Social emotional** |  |  |  |  |  |  |  |  |  |
| Off track | 153 | (11.7) | 381 | (10.9) | 492 | (12.5) | 1026 | (11.7) |  |
| On track | 1157 | (88.3) | 3129 | (89.1) | 3436 | (87.5) | 7722 | (88.3) | 0.082 |
| **Overall status** |  |  |  |  |  |  |  |  |  |
| Off track | 239 | (18.2) | 579 | (16.5) | 731 | (18.6) | 1549 | (17.7) |  |
| On track | 1071 | (81.8) | 2931 | (83.5) | 3197 | (81.4) | 7199 | (82.3) | 0.050 |

**Table 4:**
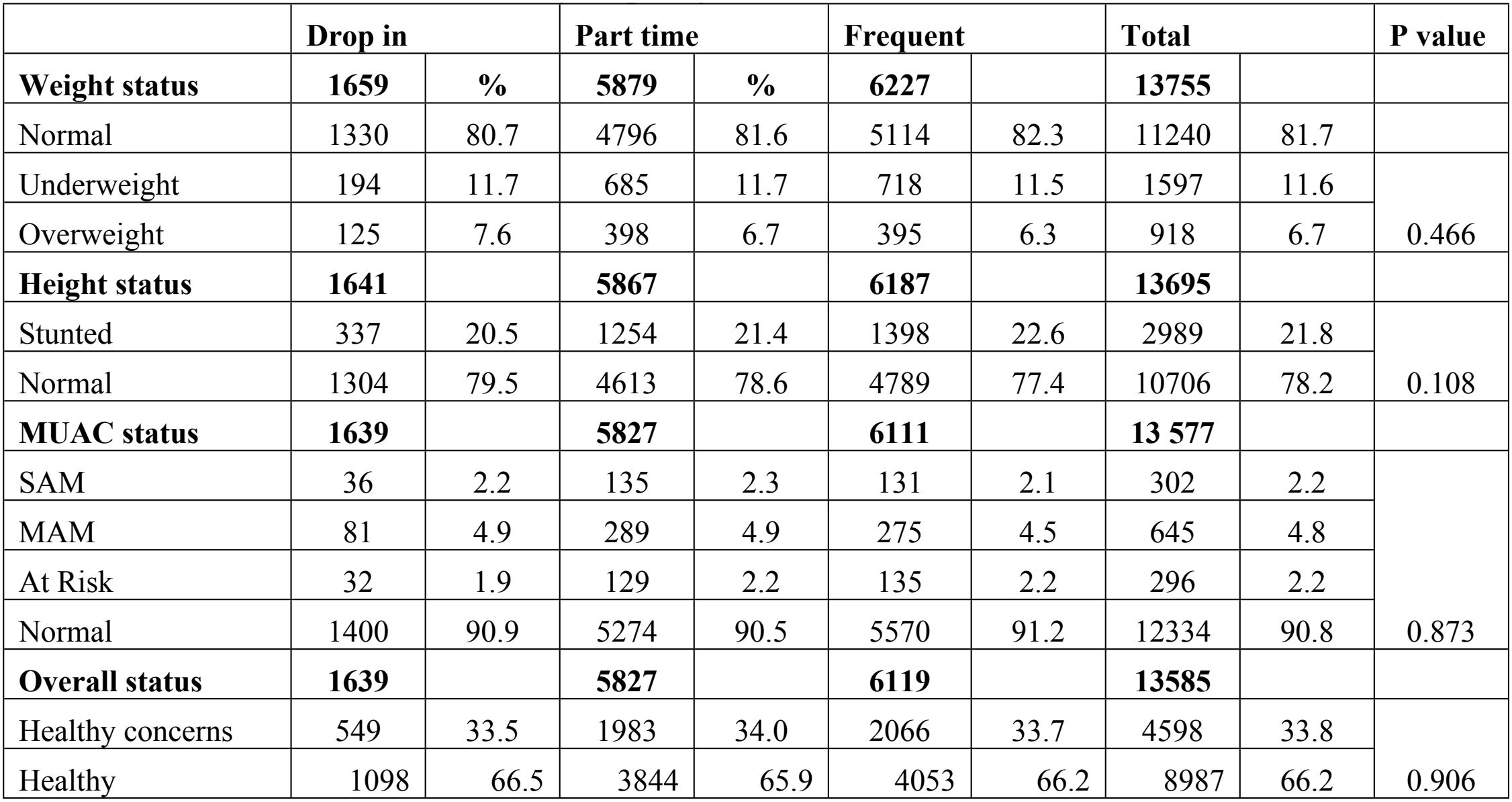
Health outcomes measures by frequency of use.

However, despite the variations noted above, qualitative data suggests daycare use provide foundational learning and school preparedness given the structured environment where children acquire early literacy, numeracy, and social skills, making the transition to formal schooling easier. *“In addition, at the daycares they learn. When the young ones start going to school, they find it easier as they have been taught in the daycares. They are taught writing too”.* Children in daycare often reach milestones faster, such as potty training and self-feeding, while also learning to socialize and communicate more effectively. *“He’s become an independent child… he couldn’t go to the washroom by himself… but now he is telling me, ’Mum, I want to go to the toilet, mum I want to pee’”*.

Evidence collected over the two years illustrates that **e**nhancing the TTCM model has led to the transformation of informal daycares into structured, professionalized institutions. The observed changes have yielded significant improvements on child safety, health and nutrition, early learning, and organizational management.

The latter has empowered managers and building parental trust. The changes were reported to result from direct training and mentorship received on financial management, child rights, and leadership. The second contributor is the provision of materials such as use of learning charts, uniforms, aprons, and hygiene buckets. Thirdly there were reflections pointing to the introduction of systemic tools such as safety forms, visitor books, and nutrition schedules. Finally, Peer-to-Peer Learning of Board of Managers allowed knowledge sharing and delegation skills. At the child level, the effects were largely described as a holistic development of the child ranging from improved socialization, language skills, and health outcomes. The process of strengthening child safety and safeguarding including implementation of formal registration through the Mtoto App, visitor logs, and reinforcing “awake” reception protocols which enhanced the setting from informal *“money-for-service”* arrangements to strict safeguarding systems. Simple aspects such as implementing “awake” reception protocol ensure children are awake upon arrival to observe their health status and prevent being left with a sick or unresponsive child.

The above reflections are corroborated by examining the relationship between these outcomes and various covariates presented in supplementary table (S1). Result show that the child’s attendance is not necessarily a determining factor but the longer they are in the network, the better the gains. For example, data show that duration of a daycare in the TTK network is not associated with improvement in cognitive status of the child (OR: 1.00; 95% CI: 0.99, 1.01). However, a decrease of duration of use by a month is associated with a 3% decrease in cognitive status of the child (OR: 0.97; 95% CI: 0.96, 0.98). Female children had a 20% chance of exhibiting positive cognitive status compared to the boys; (OR: 0.80: 95% CI: 0.71, 0.91), P<0.001. In terms of language, a decrease in utilization of day care by a month is associated with a 4% decrease in language status (OR: 0.96; 95% CI: 0.95, 0.98). There were no other associations. As for motor status, there were no associations with covariates examined. In terms of social emotional status, a decrease in utilization of day care by a month is associated with a 4% decrease in social emotional status of the child (OR: 0.96; 95% CI: 0.95, 0.98). As for the overall status, a decrease in utilization of daycare by a month is associated with a 3% reduction in the overall status of the child (OR: 0.97; 95% CI: 0.96, 0.99). Female children had a 16% chance of exhibiting positive status compared to the boys; (OR: 0.84: 95% CI: 0.74, 0.93), P<0.001. -S1

The second outcome is the percentage of children who are stunted defined as a child’s height being much lower than the average for their age, indicating chronic malnutrition. Overall, 66.2% of children were classified as healthy with no significant differences between user groups; (p = 0.906). Only 21.8% were classified as stunted with no significant differences across the user groups, (p = 0.108). The vast majority of participants had normal weight status (81.7% overall), followed by underweight (11.6%), and overweight (6.7%), with no variation between groups (p = 0.466). Use of MUAC (Mid-Upper Arm Circumference) show that 90.8% of the monitored children were classified as normal. Acute malnutrition rates are low, with 4.8% categorized as MAM (Moderate Acute Malnutrition), 2.2% as SAM (Severe Acute Malnutrition), and 2.2% classified as At Risk.

Results from random-effects logistic regression analysis are presented in Supplementary table 2 (S2). The analysis shows that sex of the child is the most consistent and strong predictor across almost all health status outcomes measured. For example, there were no associations between weight status and all the features examined, except that female have a 25% chance of being normal weight compared to males (OR: 1.25; 95% CI: 1.15, 1.35). The second message is that duration of daycare in partnership, duration of child in daycare, and average monthly attendance generally show little to no association with most health status metrics, with a few specific exceptions. For example, in terms of height status, a decrease in average attendance days by one day is associated with a 2 % reduction in height status of the child (OR: 0.98; 95% CI; 0.98, 0.99), p<0.001. There was also a significant association between gender and height status, with females having 31% chance of being normal height compared to males: (OR: 1.31; 95% CI: 1.21, 1.42), p<0.001. In terms of the MUAC results, an increase in the duration of a child in the day care by one month is associated with 1% improvement in normal status of the child (OR: 1.01; 95% CI: 1.00, 1.02), p=0.002. The results further showed that an increase in the duration of a child in the daycare by one month is associated with a 1% improvement in the overall health status of the child (OR: 1.01; 95% CI: 1.00, 1.01), p=0.002. There was also a significant association between gender and overall health status, with females having 25% chance of being healthy compared to males (OR: 1.25; 95% CI: 1.15, 1.33), p<0.001.

There was evidence that these effects are partly a result of structured daily routines implemented using timetables for feeding, playing, and sleeping which facilitated reduction of disorder and improve consistency of care. There was a move toward nutritional diversity and proactive health interventions that were previously absent such as replacing inconsistent, home-packed cold meals with professionalized feeding programs. This entailed uniform feeding: where children were shifted to warm, balanced, and uniform meals based on a food timetable, which eliminated peer pressure among children who previously brought different types of food. Parents noted that daycares now provide ingredients they cannot always afford at home. The impact of this is reduced feeding inequities among children, improved dietary diversity, and better preventive health monitoring. One parent observed, *“Children used to come with food, and by the time it was time to eat, the food was cold. But now, they eat uniform food, warm food, and a well-balanced diet”*.

The other set of improvements were identified resulting from structured Early Childhood Development and Education (ECDE) components. Educational impacts were realized through the physical transformation of the daycare environment and the adoption of age-appropriate play and learning. This was achieved through learning materials where daycares were equipped with educational manipulatives enabling children to learn shapes, colours, count and identify letters. There was also age-appropriate programming where managers adopted programs tailored to different age groups to provide better cognitive stimulation. This together with **s**ocialization through timetables ensured set times for outdoor play, arts & crafts, story time, music & dance, which helped children, especially introverts, learn to share and socialize. *“Our daycare has some charts… You can now see it as a daycare because of the charts”. Parents are often “in awe” because their two-year-old “can be able to hold a pen and write” or count from 1 to 10*.

### Effect on ability to work and income

This domain was a key primary indicator of scaling deep. We measured this through the percentage of female caregivers who report reduced unpaid care work and increased time to participate in income-generating activities. This data is derived from the user survey among about 1,300 women. Table 5 provides a summary of survey respondents. Over 90% of the respondents live in the same location for the last six months with 95% of the long stay respondents living in the same location compared with the short stay at baseline: p=0.021. There were no significant differences at end line. About 70% have lived in the same location between 1 and 5 years for both periods, and an average period of 4 years, with significant differences between the two exposure groups at baseline but none at end line. Nearly 46% and 40% were less than 30 years of age at baseline and end line respectively, with an average age of 31 years in both periods. Majority (86%) had either secondary or tertiary levels of education. About a quarter were not in any relationship while about two-thirds (65%) were married.

**Table 5:** Characteristics of study participants.

|  | **Baseline** |  |  |  | **End line** |  |  |  |
|  | **Short stay** | **Long stay** | **Total** | **P value** | **Short stay** | **Long stay** | **Total** | **P value** |
|---|---|---|---|---|---|---|---|---|
| Live current location | **732 (%)** | **584 (%)** | **1316(%)** |  | **589 (%)** | **769 (%)** | **1358 (%)** |  |
| For six months | 91.4 | 94.7 | 92.9 | 0.021 | 94.2 | 94.3 | 94.3 | 0.968 |
| **Living location for** | **730** | **583** | **1313** | <0.001 | **589** | **768** | **1357** | 0.459 |
| < One year | 14.7 | 5.8 | 10.7 |  | 6.5 | 7.2 | 6.9 |  |
| 1-5 years | 69.2 | 69.5 | 69.3 |  | 66.6 | 69.4 | 68.2 |  |
| 6-10 years | 12.6 | 18.5 | 15.2 |  | 22.8 | 19.3 | 20.8 |  |
| 11-41 years | 3.6 | 6.2 | 4.7 |  | 4.2 | 4.2 | 4.2 |  |
| Average (years) (SD) | 3.4 (3.7) | 4.5 (4.3) | 4(4.0) | <0.001 | 4.6 (4.3) | 3.7 | 4.3 (3.9) | 0.136 |
| **Age** | **639** | **519** | **1158** |  | **525** | **662** | **1187** |  |
| 20-24 years | 15.0 | 8.3 | 12.0 | <0.001 | 7.4 | 8.2 | 7.8 | 0.885 |
| 25-29 years | 36.9 | 30.1 | 33.9 |  | 32.4 | 34.4 | 33.5 |  |
| 30-34 years | 27.2 | 26.8 | 27.0 |  | 28.8 | 28.4 | 28.6 |  |
| 35-39 years | 14.1 | 22.5 | 17.9 |  | 20.4 | 18.9 | 19.5 |  |
| 40+ years | 6.7 | 12.3 | 9.2 |  | 11.0 | 10.1 | 10.5 |  |
| Average age (SD) | 29.9 (5.6) | 32.3 (6.4) | 31.0 (6.1) | <0.001 | 31.9 (6.1) | 31.6 (6.5) | 31.8 (6.3) | 0.518 |
| **Education level** | **732** | **584** | **1316** |  | **589** | **769** | **1358** |  |
| Primary or lower | 9.0 | 12.7 | 10.6 | 0.172 | 10.3 | 10.3 | 8.8 | 0.149 |
| Secondary | 43.0 | 40.2 | 41.8 |  | 45.2 | 45.2 | 41.2 |  |
| Tertiary level | 45.8 | 44.5 | 45.2 |  | 55.4 | 55.4 | 46.1 |  |
| Did not disclose | 2.2 | 2.6 | 2.4 |  | 5.3 | 5.3 | 3.9 |  |
| **Marital status** | **732** | **584** | **1316** |  | **589** | **769** | **1358** |  |
| Not in relationship | 23.1 | 24.1 | 23.6 | 0.448 | 23.9 | 19.9 | 21.6 | 0.245 |
| Single | 5.7 | 8.0 | 6.8 |  | 6.8 | 7.5 | 7.2 |  |
| Married | 66.4 | 63.2 | 65.0 |  | 64.9 | 67.5 | 66.3 |  |
| Widowed/Divorced | 3.6 | 3.8 | 3.6 |  | 3.2 | 4.4 | 3.9 |  |
| Did not disclose | 1.2 | 0.9 | 1.1 |  | 1.2 | 0.7 | 0.9 |  |
| **Economic status** | **732** | **585** | **1317** |  | **589** | **769** | **1358** |  |
| Poor (two low quintiles) | 43.7 | 41.9 | 42.9 | 0.504 | 37.7 | 36.7 | 37.1 | 0.700 |
| Non-poor (3 upper quintiles) | 56.3 | 58.1 | 57.1 |  | 62.3 | 63.3 | 62.9 |  |

Survey data provides the impact of enhancements on the primary outcomes at parent level-assessed through several aspects outlined in table 6. One key metric is whether use of daycare created time to work more hours, where a 3.2 percentage point reduction was realized with no differences between the two time points. There were no statistical associations between this metric and most of the attributes considered except that those who use daycare for more than 2 days a week are 3 times more likely to report that use increased time to work (OR 3.0 95% CI 2.3, 3.8), p<0.001. Those with secondary education were also less likely to report this compared with those who attained primary education: OR 0.61 (0.39, 0.94) ,P=0.025. Similarly, those with tertiary education were less likely to report that use created time to work more hours (OR 0.54; 95% CI: 0.35, 0.84; (S3).

**Table 6:**
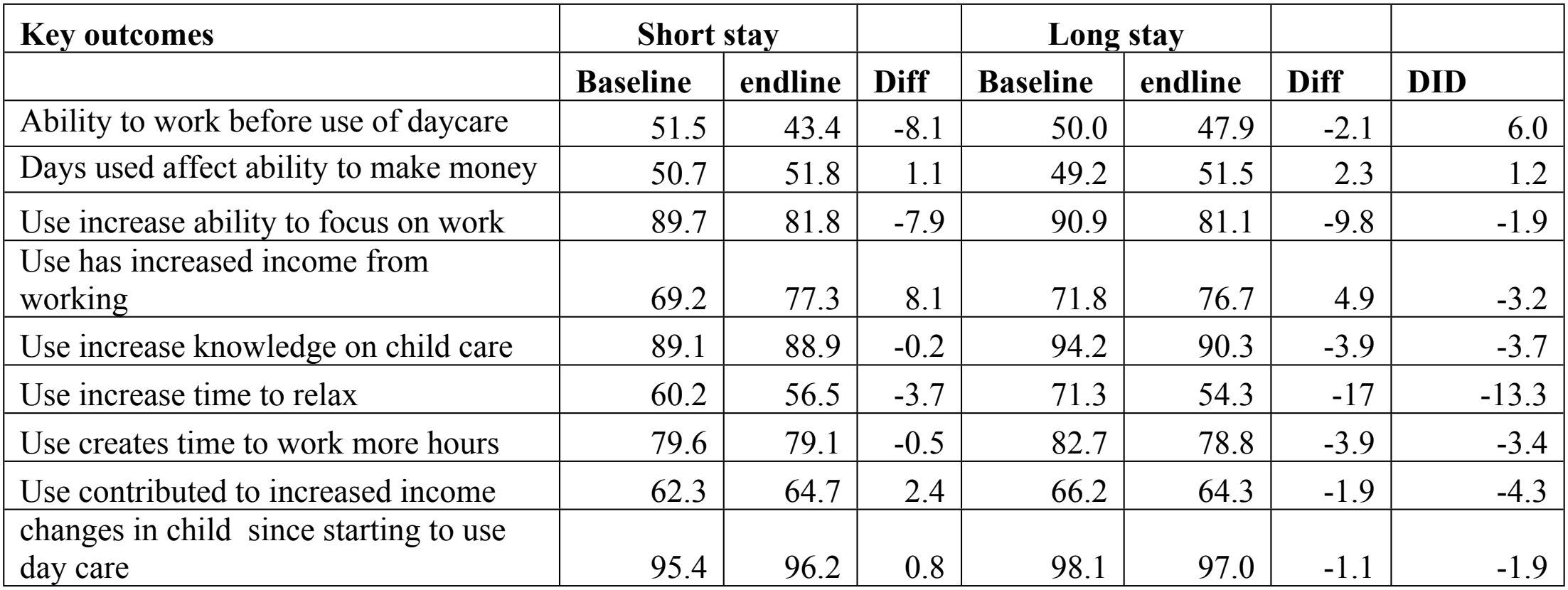
Difference and difference analysis on effect of use on various outcomes.

| **Key outcomes** | **Short stay** |  |  | **Long stay** |  |  |  |
|  | **Baseline** | **endline** | **Diff** | **Baseline** | **endline** | **Diff** | **DID** |
|---|---|---|---|---|---|---|---|
| Ability to work before use of daycare | 51.5 | 43.4 | -8.1 | 50.0 | 47.9 | -2.1 | 6.0 |
| Days used affect ability to make money | 50.7 | 51.8 | 1.1 | 49.2 | 51.5 | 2.3 | 1.2 |
| Use increase ability to focus on work | 89.7 | 81.8 | -7.9 | 90.9 | 81.1 | -9.8 | -1.9 |
| Use has increased income from working | 69.2 | 77.3 | 8.1 | 71.8 | 76.7 | 4.9 | -3.2 |
| Use increase knowledge on child care | 89.1 | 88.9 | -0.2 | 94.2 | 90.3 | -3.9 | -3.7 |
| Use increase time to relax | 60.2 | 56.5 | -3.7 | 71.3 | 54.3 | -17 | -13.3 |
| Use creates time to work more hours | 79.6 | 79.1 | -0.5 | 82.7 | 78.8 | -3.9 | -3.4 |
| Use contributed to increased income | 62.3 | 64.7 | 2.4 | 66.2 | 64.3 | -1.9 | -4.3 |
| changes in child since starting to use day care | 95.4 | 96.2 | 0.8 | 98.1 | 97.0 | -1.1 | -1.9 |

We also explored the effect of daycare on income. This was measured by whether the number of days used affected ability to make money, whether use of daycares contributed to increased income, and whether use increased income from working. There was a 1.2 percentage point increase on the respondents reporting that the number of days used for daycare services increased their ability to make money but this was not statistically significant. There were no statistically significant associations between this indicator and various covariates analyzed except those using daycare more than 2 days a week, were thrice likely to report that number of days used affected ability to make money: OR 2.64 (2.0, 3.41), P<0.001. Single respondents were also more likely to report this: OR 1.23 (1.1, 1.5), P=0.032. Those with tertiary education were less likely to report this compared with those who attained primary level education: OR; 0.66: 0.48, 0.90); P=0.011. Similarly, those in lowest two quintiles were more likely to report increased income: OR: 1.21 (1.1, 1.46) P=0.036.

The second metric used to measure effects on income included the Likert-type scale question which sought to explore the extent to which use of daycare contributed to increased income with response options being increased a lot, increased a bit, and not increased at all. Overall, there was a 4.2 percentage point reduction with no statistically significant associations between this metric and the various covariates except those using daycare more than 2 days a week, were twice likely to report use contributed to increased income: OR 1.8 (1.42, 2.28), P<0.001. The third metric sought to explore whether use of daycare increased respondents’ income they generally get from working, with response options being strongly disagreed, disagreed, neither agreed nor disagreed, agreed and strongly agreed. The overall result is that there was 3.2 percentage reduction. There were no associations with all other covariates except period in the program.

An attempt was made to explore whether use of day care provides more time for women to relax or have time for personal care. When they were asked if they agreed that use of daycare has made them have spare time to relax at home, there was 13.3 percentage point reduction. Regression analysis showed that the likelihood of reporting more time to relax as a result of using daycares was not associated with age and education. However, those who use daycare more than 2 days week were also more likely to report the same: OR: 1.88 (1.48, 2.39), P<0.001. In addition, women in the lowest wealth quintiles were significantly less likely to report that use of daycare increased their time to relax (OR: 0.65; 95% CI: 0.59, 0.78), P<0.001

### Effect on unpaid care work

Overall, there was a 0.7 percentage point reduction on time spent on unpaid care work among the respondents; 5.7 hours (representing 23% of women’s time in a day) at baseline and 5.0 hours at end line about 21% of the women’s time in a day table 7. The average time used for productive paid work was 9.6 hours at baseline, representing 40% of women’s time, with no significant differences between groups and 9.1 hours at end line representing 48% of their time. Another important indicator is time spent on personal care such as resting, relaxing watching TV/movies, listening to music and doing personal grooming or taking any form of break.

**Table 7:** Time used for various activities.

|  | **Baseline** |  |  |  | **End line** |  |  |  |
|  | **Short stay** | **Long stay** | **Total** | **P value** | **Short stay** | **Long stay** | **Total** | **P value** |
|---|---|---|---|---|---|---|---|---|
| **Average time for** | **519\*(hrs)** | **424 (hrs)** | **943 (hrs)** |  | **420\* (hrs)** | **561 (hrs)** | **981 (hrs)** |  |
| Productive paid work | 9.6 | 9.5 | 9.6 | 0.682 | 9.1 | 9.1 | 9.1 | 0.781 |
| Productive unpaid work outside home | 1.4 | 1.5 | 1.4 | 0.234 | 0 | 0 | 0 | NA |
| Unpaid productive work (production of goods) | 1.3 | 1.7 | 1.4 | 0.311 | 0 | 0 | 0 | NA |
| Unpaid productive work (provision of services) | 5.2 | 4.9 | 5.1 | 0.013 | **5.2** | **4.8** | **5.0** | 0.026 |
| **Overall unpaid care work** | **5.8** | **5.6** | **5.7** | **0.260** | **5.2** | **4.8** | **5.0** | **0.028** |
| **Personal activities** | **451** | **338** | **789** |  | **420** | **561** | **981** |  |
| Personal care | 2.7 | 2.7 | 2.7 | 0.731 | 2.2 | 2.5 | 2.4 | 0.021 |
| Personal activities | 3.1 | 3.0 | 3.1 | 0.645 | **2.7** | **3.1** | **2.9** | 0.160 |
| Sleeping | 8.3 | 8.3 | 8.3 | 0.688 | 8.5 | 8.5 | 8.5 | 0.987 |
| Social media | 1.5 | 1.8 | 1.6 | 0.418 | 1.7 | 2.1 | 1.9 | 0.396 |
| Religious services | 2.5 | 7.1 | 6.7 | 0.418 | 7.5 | 7.7 | 7.6 | 0.837 |
| Eating | 2.9 | 2.9 | 2.9 | 0.946 | 2.8 | 2.9 | 2.8 | 0.726 |

On average, women spend 2.7 and 2.4 hours (representing 11% and 12% of their time in a day) on personal care. Time spent on religious services such as praying or worshiping was around 2.7 hours. Another 1.6 and 1.9 hours at base line and end line respectively on social media.

Results from regression analysis show no significant associations between baseline and end line: (IRR: 0.97; 95% CI: (0.88, 1.06); p=0.533. Those that have been in program longer were less likely to spend more time in unpaid care work compared to short stay: IRR: 0.94; 95% CI: (0.89,0.98); P=0.013. There was no association with age and unpaid care work. However, single women were significantly less likely to experience unpaid care work compared to married women: (IRR: 0.89; 95% CI: 0.89, 1.02) p=0,001. In the same vein, those with higher levels of education -tertiary were also less likely to report higher levels of unpaid care work compared with those with primary level of education: (IRR: 0.91: 95% CI: 0.83,0.98); P=0.023. After controlling for various attributes, women from the lowest quintiles are more likely to report higher levels of unpaid care work compared to those in upper quintiles (IRR: 1.06; 95% CI: 1.01, 1.12).; P=0.014-supplementary table 3 (S3).

Qualitative insights points to the pathways in which enhanced interventions on daycare generated these impacts. Firstly, use of daycares reduces unpaid care work by delegating domestic chores, providing nutritional support, and creating a framework that allows mothers to transition from unpaid labor to income-generating activities. Daycares directly reduce the time mothers spend on repetitive household tasks such as laundry and meal preparation. Daycare managers often handle cleaning clothes when a child “soil” them, which prevents the mother from having to do it at the end of a long day. One respondent noted: *“Sometimes I find that if the baby has messed up, she has cleaned the clothes… Meaning that day I will not wash clothes and will extend until weekend. It helps me a lot”.* In terms of chores related to cooking and nutrition, daycares absorb the labor-intensive task of preparing balanced meals. This is particularly helpful for mothers who are working in environments where they cannot cook. A parent reported: *“They are providing everything so at home the work is even easier. Because when the kids get home, they already have had porridge so it makes it a little bit easier”,* preventing maternal stress and labor of managing child health issues that arise from a poor diet.

The second approach in how daycares facilitate reduced unpaid care work is enabling mothers transition to paid employment. By securing the child in a safe environment, daycares act as “business incubators,” allowing mothers to repurpose their time for paid work. There were examples where daycare managers actively coach mothers to seek employment once child-minding is no longer their primary daytime responsibility. One manager shared: *“There are mothers who come here claiming they have no money, and I tell them bring the kid here and for you, go and wash people’s clothes… give them ideas for business”.* This push prevents mothers from “*economic stagnation*”, where they are encouraged not to use the freed time for leisure but to “*push themselves to do something*” or *“look for a business to do because it will help her and also help the child”.* For some mothers, daycare itself has become a business venture where they monetize care logistics. The daycare ecosystem has transformed what was previously unpaid logistical labor (like walking children to school) into paid opportunities for other women in the community. Instead of every mother spending unpaid time transporting their children, some daycares facilitate community hiring. One manager described how a woman earns money by picking up children: *“She takes the kids to school in the morning, and picks them in the evening. So my daycare has helped her because she’s not going around looking for work, and she is earning”.* Daycare networks therefore create new paid jobs for women by transforming previously unpaid domestic logistics into income-generating opportunities and by serving as business incubators that empower mothers to enter the workforce

Reduced unpaid care work also manifests in how it impacts health-related labor reduction. Daycares reduce the “*unpaid physical toll*” and the future labor of nursing a sick child by protecting them from harsh work environments. It was noted that it helps avoid occupational hazards. When mothers take children to work, they are exposed to bad weather and disease. By keeping the child at a daycare, it *“Limits sickness while she is here, it is easy. More than when you go with her, and you are working”*.

Despite the impacts that directly help reduce unpaid care work, end line data indicate limited opportunities in redistribution of chores between genders within the home. This was associated with gendered expectations. Some mothers feel they cannot distribute chores equally because of the perception that *“men can’t handle everything”* or because one partner leaves for work earlier than the other. One respondent suggested that for daycares to help with this, they might need to use parent meetings to teach men “*the importance of helping at home*”. Overall, parents expressed that achieving an equal distribution of household chores with men is often difficult due to established gender roles and practical employment constraints. The perceptions that men’s capacity for housework appears to be perpetuated by a sentiment among some mothers that men are not equipped to handle a full share of domestic labor. One respondent explained her choice to take on more work: *“I usually say to myself, I better wake up early and just leave a few chores for him because men can’t handle everything”.* This perspective suggests that women may intentionally limit the chores assigned to men to avoid overwhelming them. Additionally, the provider role of men often framed around their responsibility to earn an income outside the home, is used as a justification for their limited involvement in chores, expressed in various ways. For example, men were perceived to experience physical exhaustion with a respondent mentioning she limits her husband’s chores because *“He will get tired and he is supposed to go out looking for us”.* Limited involvement was also linked to employment schedules where the distribution of labor often depends on work hours. Employment schedules impact the distribution of household roles by creating logistical imbalances and prioritizing the needs of the primary breadwinner, which often results in women taking on a larger share of unpaid labor. Women may choose to handle more tasks to ensure their partners remain productive for paid work.

Involvement of male partners is also limited by logistical constraints of work hours. The timing of when a partner starts their workday dictates who performs the morning or evening chores. One respondent noted that equal distribution is often impossible because of staggered start times: **“***It depends with where one is employed. Sometimes maybe you might think to distribute them equally but it can’t. Maybe one will leave the house early and leave the other person a bigger part to do*.

## Discussion

The study aimed to assess the impact of scaling deep on four key outcomes. The primary outcome was the impact on reducing and redistributing unpaid care work. Other outcomes include the effect on improved quality of childcare services; improved business and child outcomes. Overall, the enhancements implemented had positive impacts on reducing unpaid care work, improved quality of services, child level outcomes as well as improved income for daycares.

The enhancement contributed to a marginal reduction of 0.7 percentage point on time spent on unpaid care work among respondents. At baseline women spend 5.7 hours, representing 23% of women’s time in a day on unpaid care work compared with 5.0 hours at end line, representing 21% of the women’s time in a day. This means that women who use daycare are still spending about a quarter of their time in a day for unpaid care work, which is higher than the national average of about 18.7% of a day (approximately 4.4 hours) on unpaid work for persons above 15 years and 18.1% for women in Nairobi (4.3 hours) (18). The marginal effects represent a step in the right direction and confirms the value of daycare in contributing to reduced unpaid care work (19–21). However, for these outcomes to be realized, women have to use these daycares for longer periods given that those that have been in the program longer were less likely to spend more time in unpaid care work compared to those who have used daycares for a short time. The effect was also associated with marital status with single women being significantly less likely to experience unpaid care work compared to married women. The additional burden associated with women in family unions appear to impact negatively indicating the need to enhance redistribution of roles at the family level. Unfortunately, our data suggest that redistribution of unpaid care at household level is limited by three reasons. First, there are strong gendered expectations in families characterized by the entrenched nature of cultural and practical tendency to protect the energy of the male bread winner, preventing equal split of chores. Another reason for the imbalanced roles is related to practical constraints linked to employment schedules where the distribution of labor depends on work hours rather than fairness. This continues to reinforce the male breadwinner/female caregiver dichotomy even when the woman is also working. Women thus choose to handle more tasks to ensure their partners remain productive for paid work confirming that cultural and societal norms prioritize male energy for the labor market (22). The third is logistical constraints related to jobs burdening child-related logistics making redistribution difficult. Without targeted interventions to engage men, the time freed by use of daycare services is funneled into paid work rather than leisure or equitable household sharing, perpetuated by cultural narratives and economic structures that dictate women’s roles as primary caregivers(23). Addressing these issues requires a multifaceted approach, including cultural shifts, policy changes, and increased recognition of the value of unpaid caregiving work.

Another important finding is the fact that, women with higher levels of education were also less likely to report higher levels of unpaid care work compared with those with primary level of education. Education appears protective to increased unpaid care, perhaps giving women better income to afford additional opportunities for childcare, such as hiring a nanny. Literature provides insights that education plays a protective role primarily through the increased access to formal care services reducing the reliance on unpaid family care and the shift in attitudes towards care responsibilities that education fosters, via influencing societal norms and personal beliefs about care responsibilities, leading to a more equitable distribution of care duties(24). Finally, women from the lowest quintiles are more likely to report higher levels of unpaid care work compared to those in upper quintiles. The latter continue to show how poverty limits women’s ability to engage in paid employment, further entrenching economic disparities (25).

The bigger question is among those who experience reduced unpaid care work, what are the pathways upon which this outcome is experienced. Daycares reduces unpaid care work through delegating domestic tasks that reduce the time mothers spend on repetitive household tasks such as laundry and meal preparation. Daycares absorb the labor-intensive task of preparing balanced meals which end up providing nutritional support reducing stress related to poor dieting. It was also clear that daycares create a framework that allows mothers to transition from unpaid labor to income-generating activities by allowing mothers to repurpose their time for paid work and prevents them from “*economic stagnation*”. One approach not common in literature is how reduced unpaid care work impacts health-related labor reduction. Daycares reduce the “unpaid physical toll” and the future labor of nursing a sick child by protecting them from harsh work environments, where mothers take children to work where they are exposed to bad weather and disease. Thus, using daycares enables children to be healthy via play and stay in a healthy care environment.

The impact of reduced unpaid care work, has potential implications on increased income with about half of the women reporting that the number of days used for daycare services increased their ability to make money. Increased income was associated with those who use daycare more frequently. These findings affirm the understanding that increased use of quality daycare both reduces unpaid care work as well as increased income for low-income women(26, 27). However, it does not seem to offer women’s spare time to relax at home, with data showing a ten-percentage point reduction, from 65% at baseline to 55% at end line. However, the likelihood of reporting replaced time was associated with long time use of daycares compared to short stay. In addition, women in the lowest wealth quintiles were significantly less likely to report that use of daycare increased their time to relax. The latter is likely to be associated with the fact that women from the lowest quintiles may be focused on income generating activities with limited time for personal care time .

Our second set of impacts of scaling deep is the effect on quality services. Our data shows that long term improvements in the operational aspects of daycare together with the recent enhancements as part of scaling deep improved quality of services. Over time, in two thirds of the assessments, daycares retained quality status that is above the threshold while another 14%, indicated improvement on their quality with nearly 20% of the visits, daycares remained below the quality standards or retrogressed. Improved quality is a factor of daycare manager’s education and long-term exposure to the program interventions. It is likely that better education among daycare managers facilitate better understanding of intervention elements including early childhood content as well as better use of technology driven platforms enhanced during the scale deep period. Literature suggests that quality childcare services in low-income settings is influenced by financial stability, community involvement and strengthening management (28). This calls for policy frameworks and requires a comprehensive approach to ensure that childcare services can continue to operate effectively over time.

Our third set of impacts relate to utilization. We hypothesized that improved quality will attract more users leading to better business outcomes. Utilization patterns varied with user type. The older daycares are dominated by frequent users indicating continued trust and potentially improved quality that shape utilization. For daycares above 18+ months, displays the most dramatic shift during the scaling deep period (2024–2026). These findings have several implications. First, the scale deep period may have positively impacted quality and use via the capacity building activities as well as enhanced communication activities implemented. Use of technology and the improved loyalty program may have increased use over this period with a transition towards frequent users. Despite harsh economic realities reflected in what drives use, it is clear that improved use contributes to improved income for managers. Daycares that are in the partnership shorter appear to have greater income fluctuations over time compared with those in the program longer. Those in the program for over 18 months, consistently generated the highest overall earnings, and showed strong upward trends by 2025 ($181) and the first half of 2026 ($211). The improvements during the last two years could be attributed to the enhancement made due to increased managerial confidence, financial literacy and adoption of corporate-style tools such as budgeting, checklists, and workplace policies which elevate their businesses. It also reflects program maturity stemming from experiential partnership changes made over time.

Our final set of outcomes was developmental milestones for age and nutritional status. Qualitative evidence suggests daycare use provides foundational learning and pre-primary school preparedness given the structured environment where children acquire early literacy, numeracy, and social skills, making the transition to formal schooling easier. This is supported by statistically significant differences between user groups in the overall developmental status of children. However, there were mixed findings for specific constructs in relation to user type linked to several reasons. One could be the lack of uniformity upon which ECDE related interventions are delivered within the daycare or the period of exposure to the interventions. The latter is supported by the data which shows daycares that have been in the TTK network longer is associated with improvement in cognitive status of the child, while a decrease of duration of use by a month is associated with a 3% decrease in cognitive status of the child. Similar findings have been published before which shows that the impact of daycare on children’s developmental milestones is multifaceted, with both positive and negative outcomes depending on various factors such as the quality of care, the child’s background, and the specific developmental domains considered. While daycare can enhance certain developmental aspects, it may also pose challenges in others, for example children from low risk families appear to gain no cognitive advantage from daycare, as those from high risk families (29). This means the effects are nuanced and must be understood in the context of individual circumstances and the quality of the daycare environment(30). In Japan children attending childcare facilities before the age of 2.5 years demonstrated more advanced developmental behaviors at ages 2.5 and 5.5, such as forming two-word sentences and expressing emotions(31)

Finally, given that 66.2% of children were classified as healthy with no significant differences between user groups indicates a positive impact on nutritional status of children. This was achieved via increased attendance and improved structured daily routines implemented using timetables for feeding, playing, and sleeping which facilitated reduction of disorder and improve consistency of care. The fact that there was a move toward nutritional diversity and proactive health interventions that were previously absent may contribute to these outcomes. Given that the first 1,000 days are vital for long-term human capital formation, standardized daycare environment acts as a protective factor, offering nutritional and cognitive stability that is often missing in unregulated “money-for-service” arrangements. The early gains in health and cognitive foundations are solutions to the challenges of reading ability and school readiness encountered in early primary education(32).

### Program implications

What do these findings therefore mean for scaling deep childcare models. Enhancing the TTCM appear to have had positive impacts in almost all outcomes measured. The enhancements have accelerated progress towards professionalizing the informal childcare market by institutionalizing quality and the bundling of services enhancing their visibility leading to sustained business and stable childcare ecosystem. These findings validate the model illustrating that peer-to-peer mentorship and standardized training can bridge the knowledge gap (10). Professionalization of care, is a necessary alternative to the “kin support” systems which are often unavailable to families in urban centers and serves as the fundamental mechanism for unlocking time for economic productivity.

While these impacts are realized within a complex urban ecosystem, reducing “time poverty” is the strategic linchpin for enhancing women’s economic potential, our findings reveal a *“Time Poverty Paradox”:* While the TTCM improves time-use elasticity, the capacity to convert freed-up time into economic output remains difficult given structural urban informalities and family level dynamics. This underscores that reliable childcare is a necessary but insufficient condition for escaping time poverty when structural barriers persist (33). Our study has shown four clear pathways upon which these time savings are realized that has not been elucidated before. First is the direct delegation to daycare managers for various childcare tasks. Two is creating opportunities through business incubation for women where managers become economic coaches, pushing mothers to utilize freed time for specific income-generating activities. The third pathway is monetization of logistics whereby the model converts the unpaid “chore” of child transport into paid community jobs, creating a collective economy around daycare transit. Finally, time savings is also created via health-related labor reduction. By maintaining hygienic environments, the model reduces the “unpaid physical toll” of nursing children who would otherwise be exposed to occupational diseases at their mothers’ informal workplaces. This findings supports the fact that childcare as a tool for economic participation, however the “hard ceiling” of domestic labor redistribution continues to limit these gains (34, 35).

The mechanisms for deepening the benefits of daycare involve moving beyond basic care to create a collaborative, professional, and economically empowering environment. Strengthening accountability and parent engagement with managers is likely to sustain the benefits where both daycare managers and parents reinforce learning and behavioral standards to create better outcome. This will ensure consistency between the daycare and the home.

Evidence generated over the last two years shows that increased used of daycare yields better results for child level outcomes. Addressing financial hurdles for example through flexible pricing of services of both managers and parents is essential for deepening benefits. Implementing “pocket-friendly” adaptive payment structures that bundle meals and fees may prevent “debt embarrassment” create financial relicense ensuring consistent access of services for the most vulnerable. Finally, enhanced social media engagement by using digital platforms may broaden the daycare’s impact and reach more parents. Targeted male and parent engagement should leverage digital channels, such as WhatsApp, to involve fathers. This will enable shifting the focus from “female chores” to “collective family benefits” which is necessary to dismantle the gendered barriers to domestic labor redistribution.

## Conclusion

The TTCM demonstrates that market-based social franchising is a viable leverage point for intersecting women’s labor participation with early childhood development. By refining these components, the TTCM offers a robust, replicable framework for Sub-Saharan informal urban contexts, providing a pathway toward sustainable developmental outcomes and gender equity. The process of deepening impacts has generated positive outcome in reducing unpaid care work, improved and sustained quality of services as well as developmental milestones for children. While the model has successfully institutionalized quality and improved child outcomes, targeted refinements are required to maximize time poverty wealth and household equity.

## Data Availability

Data for this study will be made available upon request from the Authors

## Acknowledgments

We thank all the study participants, who provided insights on their experiences in either providing or receiving childcare services for young children. Thanks to the daycare owners and or managers who allowed us the opportunity to conduct the study, and to Cathy Nyaruiri, Cynthia Waka and Delphine Makori from TTK who were instrumental in supporting community entry and outreaches to daycare users and managers during data collection periods. We also Thanks Faith Chepkoech from TTK who supported in data management and cleaned all the program data for this analysis.

This work was carried out with the aid of a grant from the International Development Research Centre, Grant No. 110465 – 002. Ottawa, Canada, and is funded by the Government of Canada.

---

**Supplementary Table 1:** Relationship between various outcomes and covariates.

|  | **Logistic regression model** |  |  |  |
| **Outcomes** | **OR** | **95 % CI** |  | **P value** |
| **Cognitive status** |  | **Lower** | **Upper** |  |
|---|---|---|---|---|
| Day care duration in partnership **(Ref: (Continuous in months)** | 1.00 | 0.99 | 1.01 | 0.211 |
| Duration of child attending day care **Ref: (Continuous in months)** | 0.97 | 0.96 | 0.98 | <0.001 |
| Average attendance per month Ref: (**Continuous in days)** | 0.99 | 0.98 | 1.01 | 0.492 |
| Sex: Ref: Male |  |  |  |  |
| Female | 0.80 | 0.71 | 0.91 | 0.001 |
| **Language status** |  |  |  |  |
| Day care duration in partnership **(Ref: Continuous in months)** | 1.00 | 0.99 | 1.01 | 0.418 |
| Duration of child attending day care **Ref: Continuous in months)** | 0.96 | 0.95 | 0.98 | <0.001 |
| Average attendance per month **Ref: Continuous in days)** | 0.99 | 0.98 | 1 | 0.071 |
| Sex: Ref: Male |  |  |  |  |
| Female | 0.87 | 0.77 | 0.98 | 0.028 |
| **Motor status** |  |  |  |  |
| Day care duration in partnership **(Ref: Continuous in months)** | 0.99 | 0.99 | 1.00 | 0.885 |
| Duration of child attending day care **Ref: Continuous in months)** | 0.98 | 0.96 | 0.99 | 0.007 |
| Average attendance per month **Ref: Continuous in days)** | 0.99 | 0.98 | 1.00 | 0.57 |
| Sex: Ref: Male |  |  |  |  |
| Female | 0.89 | 0.78 | 1.02 | 0.11 |
| **Social emotional** |  |  |  |  |
| Day care duration in partnership (Ref: Continuous in months) | 1.00 | 0.99 | 1.01 | 0.724 |
| Duration of child attending day care Ref: Continuous in months) | 0.96 | 0.95 | 0.98 | <0.001 |
| Average attendance per month Ref: Continuous in days) | 0.99 | 0.98 | 1.00 | 0.192 |
| Sex: Ref: Male |  |  |  |  |
| Female | 0.84 | 0.73 | 0.96 | 0.017 |
| **Overall status** |  |  |  |  |
| Day care duration in partnership (Ref: Continuous in months) | 1.00 | 0.99 | 1.00 | 0.567 |
| Duration of child attending day care Ref: Continuous in months) | 0.97 | 0.96 | 0.99 | 0.001 |
| Average attendance per month Ref: Continuous in days) | 0.99 | 0.98 | 1.00 | 0.273 |
| Sex: Ref: Male |  |  |  |  |
| Female | 0.84 | 0.74 | 0.93 | 0.001 |

**Supplementary table 2:** Relationship between various use pattern and participant characteristics.

|  | **Logistic regression model** |  |  |  |
| **Outcome** | **OR** | **95 % CI** |  | **P value** |
|  |  | **Lower** | **Upper** |  |
|---|---|---|---|---|
| **Weight status** |  |  |  |  |
| Duration of day care in partnership: **Ref: (Continuous)** | 1.00 | 0.99 | 1.00 | 0.315 |
| Duration of child in daycare: **Ref: (Continuous)** | 1.00 | 0.99 | 1.01 | 0.201 |
| Average attendance per month: **Ref: (Continuous)** | 1.00 | 0.99 | 1.00 | 0.858 |
| Sex: Ref: Male<br>Female | 1.25 | 1.15 | 1.35 | <0.001 |
| **Height status** |  |  |  |  |
| Duration of day care in partnership: **Ref: (Continuous)** | 0.99 | 0.99 | 1.00 | 0.170 |
| Duration of child in daycare: **Ref: (Continuous)** | 1.00 | 0.99 | 1.00 | 0.681 |
| Average attendance per month: **Ref: (Continuous)** | 0.98 | 0.98 | 0.99 | <0.001 |
| Sex: Ref: Male | 1.31 | 1.21 | 1.42 | <0.001 |
| Female |  |  |  |  |
| **MUAC Status** |  |  |  |  |
| Duration of day care in partnership: **Ref: (Continuous)** | 1.00 | 1.00 | 1.00 | 0.008 |
| Duration of child in daycare: **Ref: (Continuous)** | 1.02 | 1.00 | 1.02 | <0.000 |
| Average attendance per month: **Ref: (Continuous)** | 0.99 | 0.98 | 1.00 | 0.696 |
| Sex: Ref: Male | 1.07 | 0.96 | 1.21 | 0.164 |
| **Overall status** |  |  |  |  |
| Duration of day care in partnership: **Ref: (Continuous)** | 1.00 | 0.99 | 1.00 | 0.760 |
| Duration of child in daycare: **Ref: (Continuous)** | 1.01 | 0.99 | 1.01 | 0.056 |
| Average attendance per month: **Ref: (Continuous)** | 0.99 | 0.98 | 1.00 | 0.128 |
| Sex: Ref: Male | 1.25 | 1.15 | 1.33 | <0.001 |

**Supplementary table 3:**
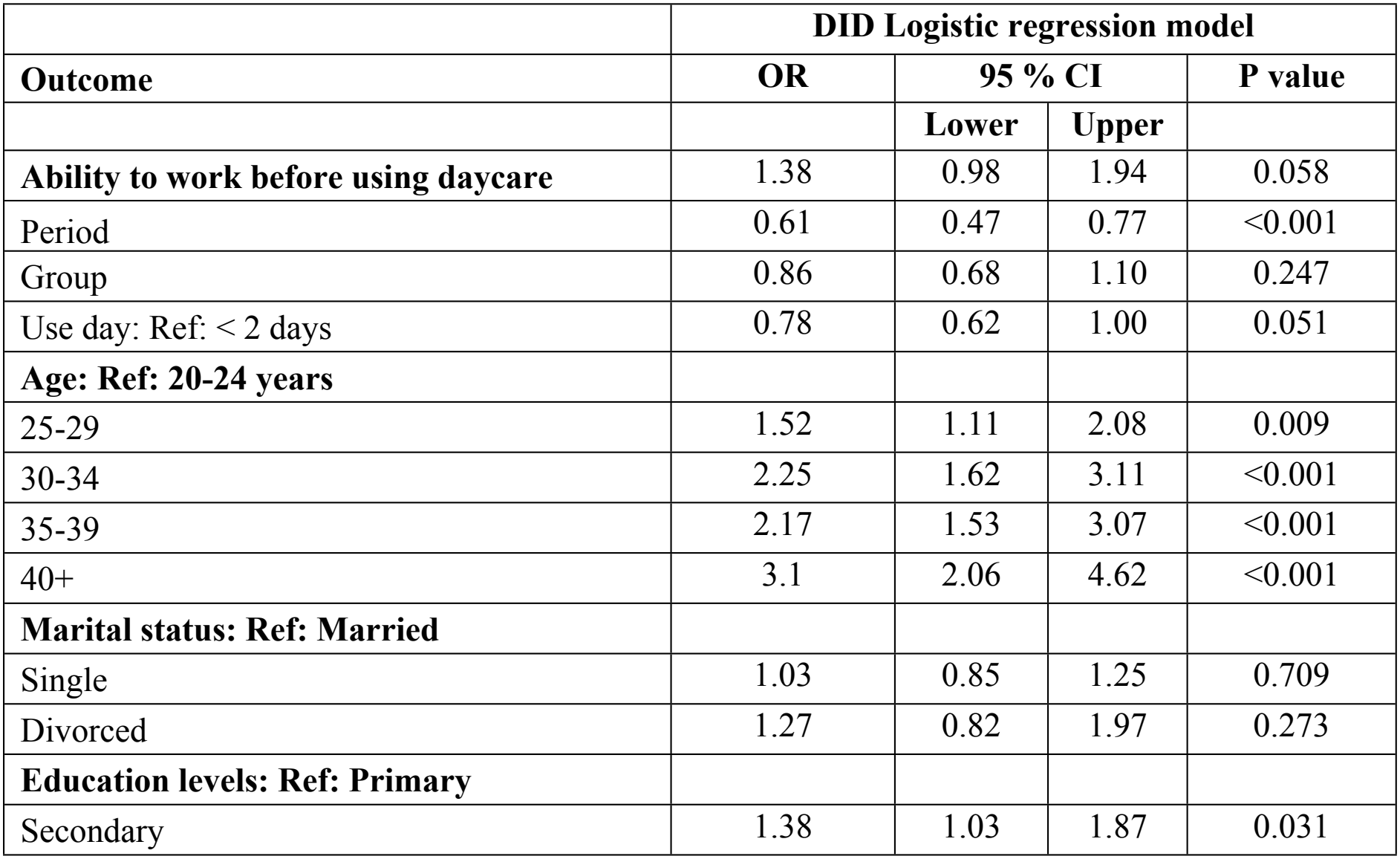
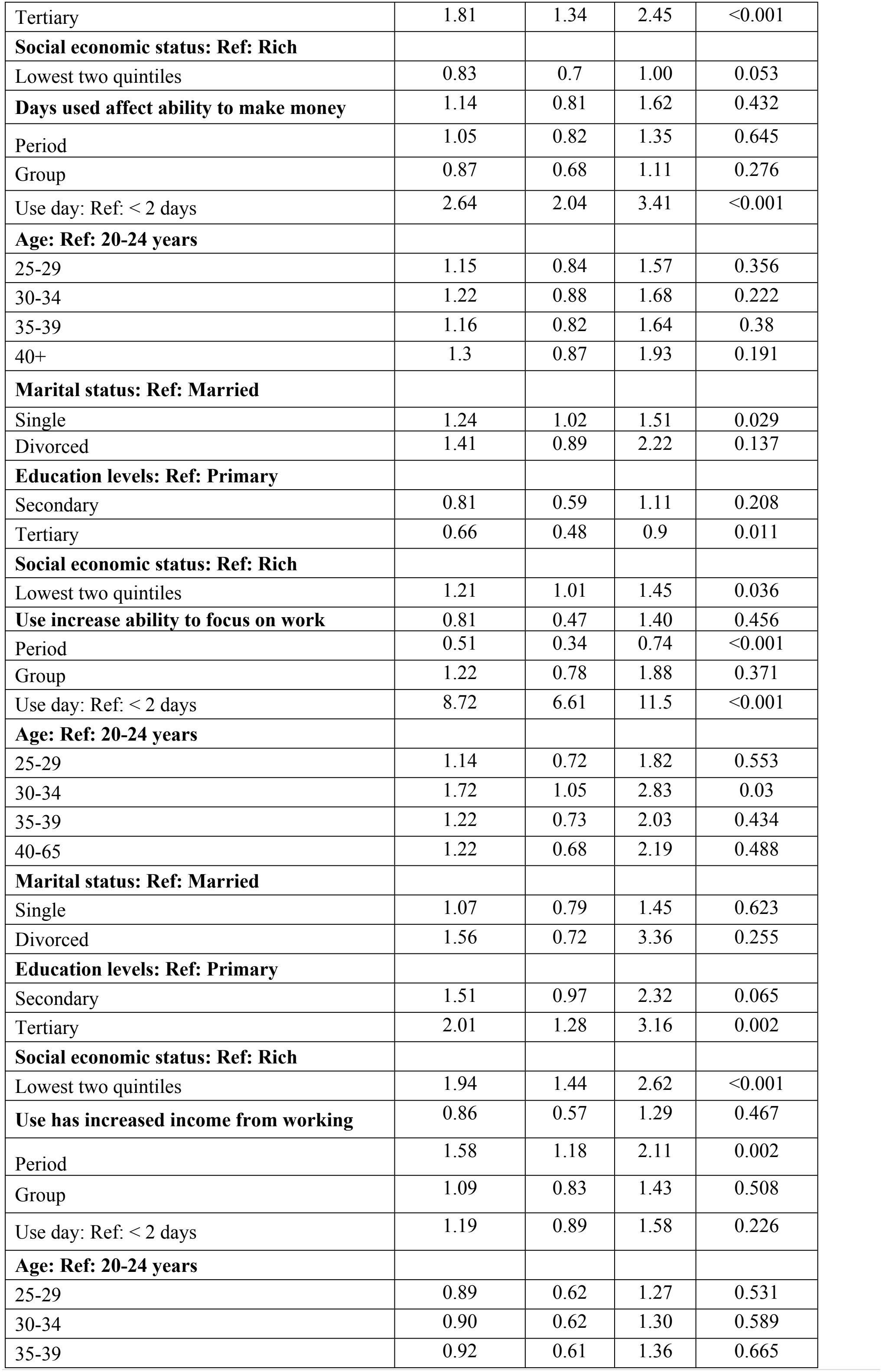
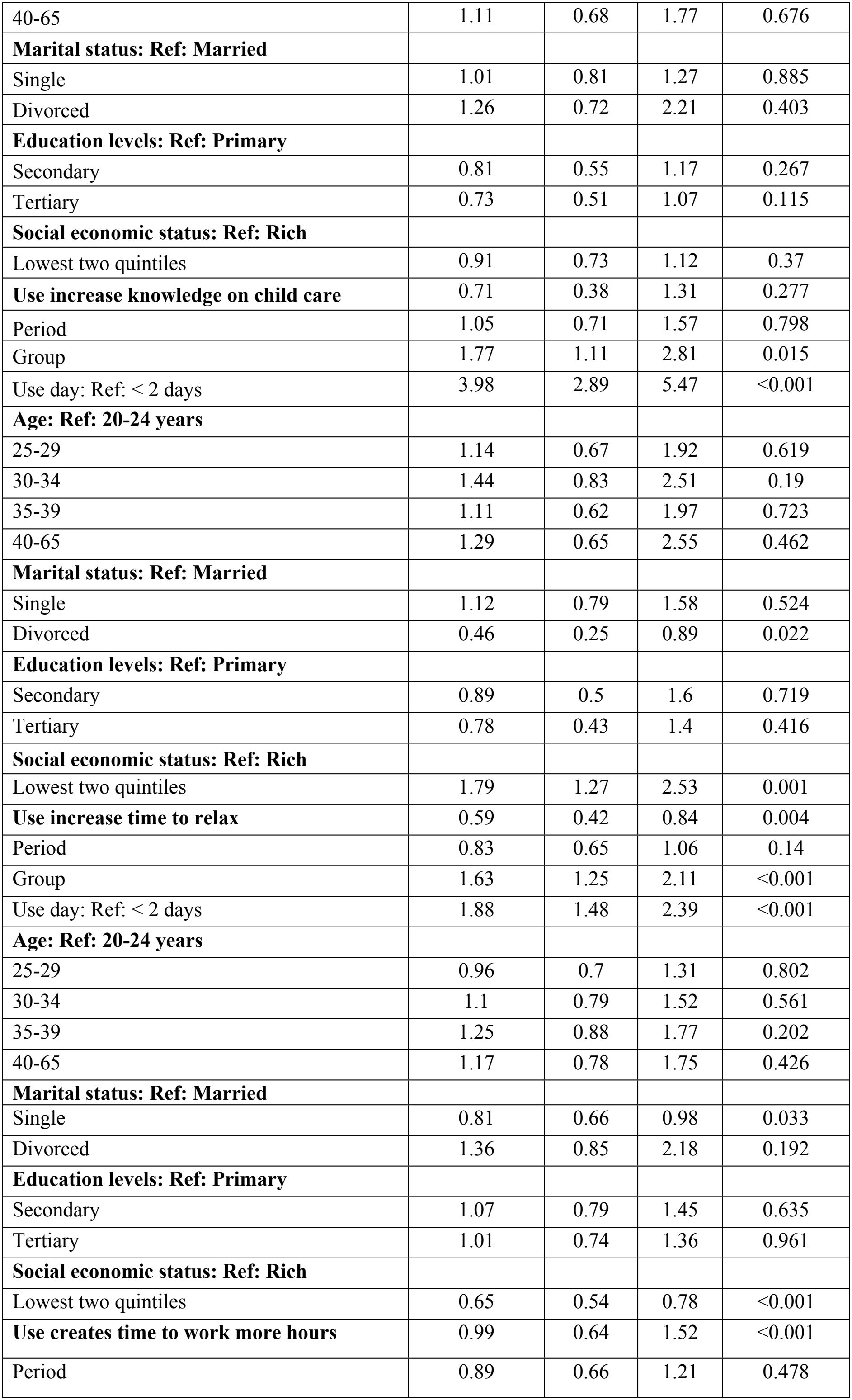
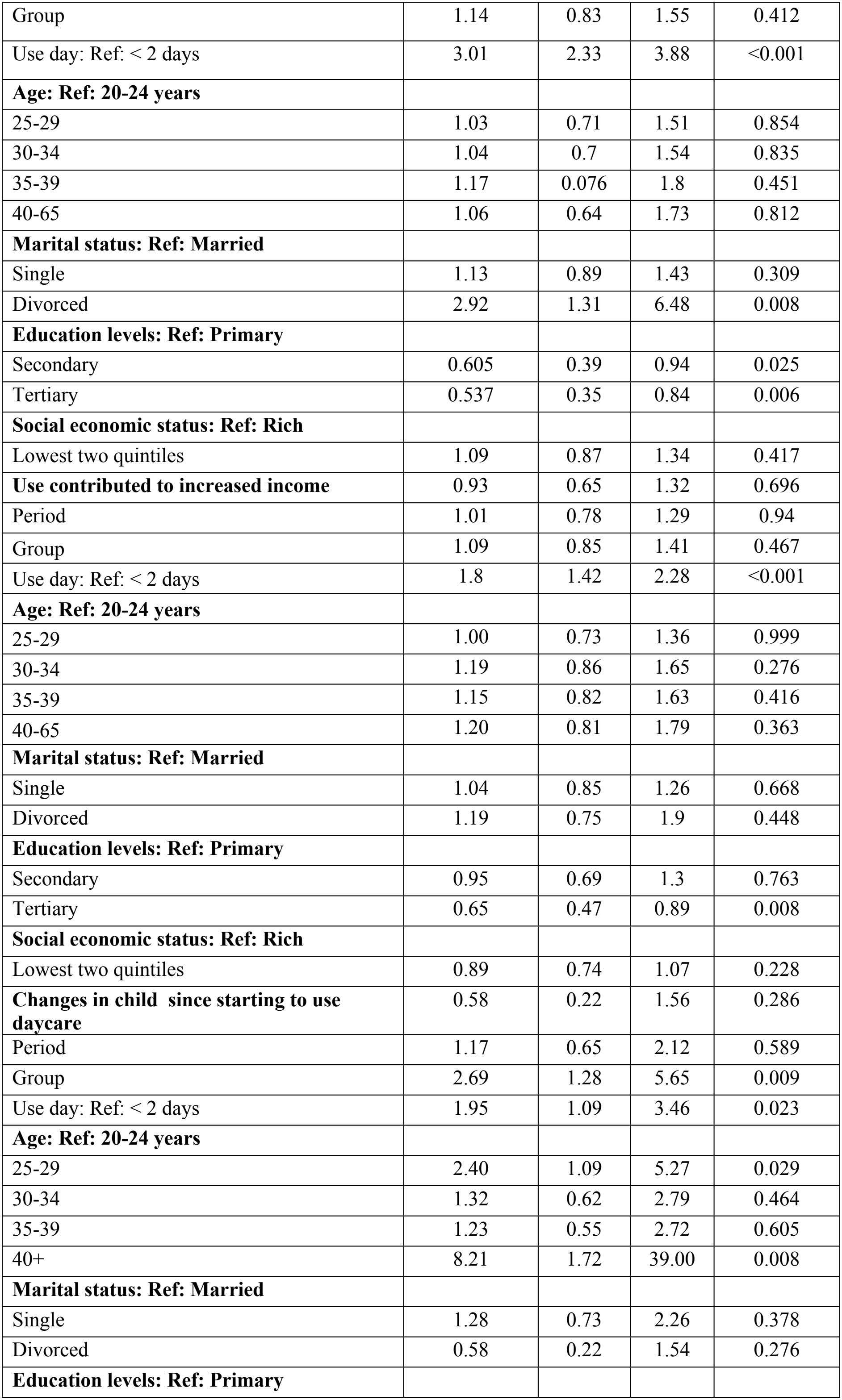
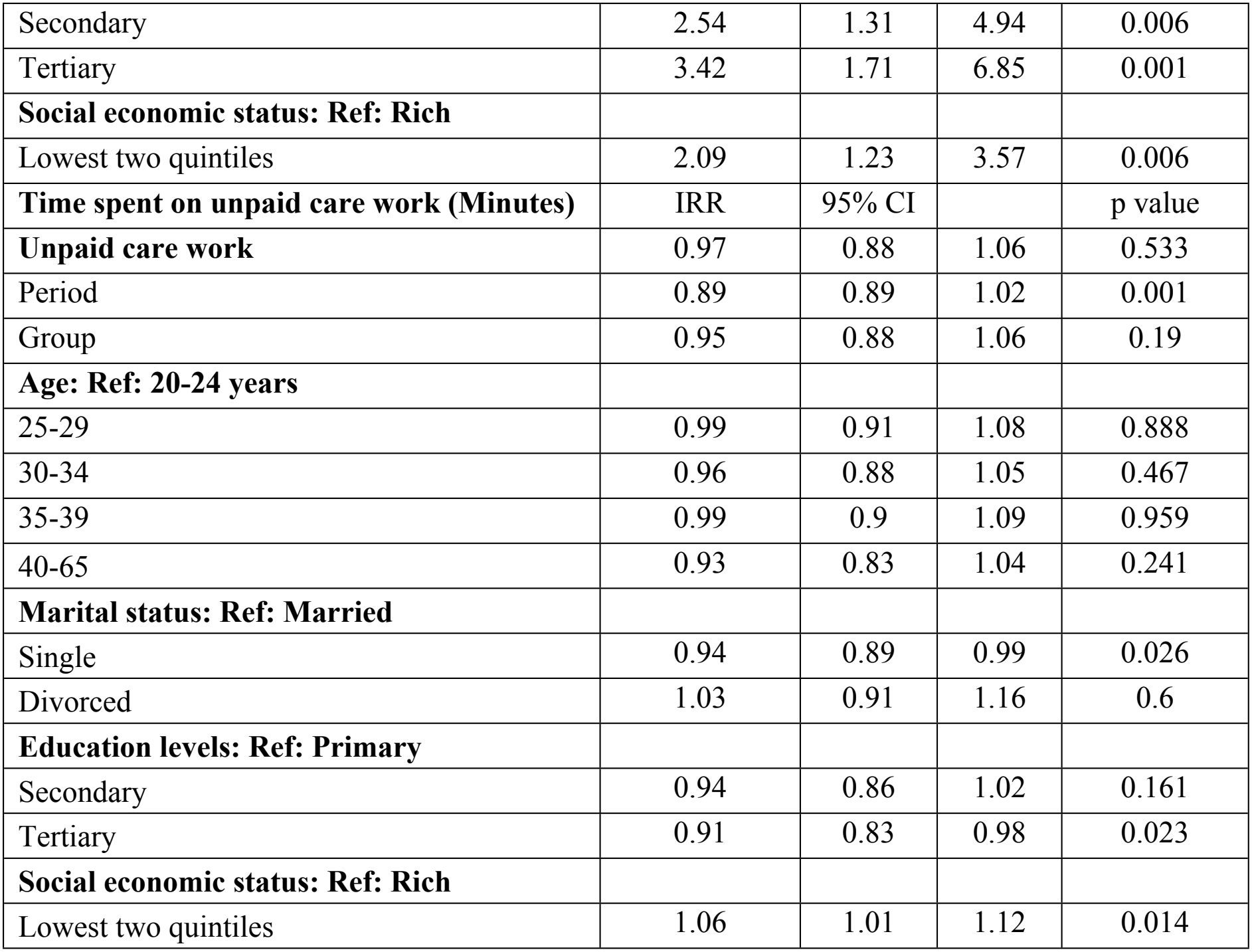
Relationship between working, income, unpaid care work and participant characteristics.

|  | **DID Logistic regression model** |  |  |  |
| **Outcome** | **OR** | **95 % CI** |  | **P value** |
|  |  | **Lower** | **Upper** |  |
|---|---|---|---|---|
| **Ability to work before using daycare** | 1.38 | 0.98 | 1.94 | 0.058 |
| Period | 0.61 | 0.47 | 0.77 | <0.001 |
| Group | 0.86 | 0.68 | 1.10 | 0.247 |
| Use day: Ref: < 2 days | 0.78 | 0.62 | 1.00 | 0.051 |
| **Age: Ref: 20-24 years** |  |  |  |  |
| 25-29 | 1.52 | 1.11 | 2.08 | 0.009 |
| 30-34 | 2.25 | 1.62 | 3.11 | <0.001 |
| 35-39 | 2.17 | 1.53 | 3.07 | <0.001 |
| 40+ | 3.1 | 2.06 | 4.62 | <0.001 |
| **Marital status: Ref: Married** |  |  |  |  |
| Single | 1.03 | 0.85 | 1.25 | 0.709 |
| Divorced | 1.27 | 0.82 | 1.97 | 0.273 |
| **Education levels: Ref: Primary** |  |  |  |  |
| Secondary | 1.38 | 1.03 | 1.87 | 0.031 |
| Tertiary | 1.81 | 1.34 | 2.45 | <0.001 |
| **Social economic status: Ref: Rich** |  |  |  |  |
| Lowest two quintiles | 0.83 | 0.7 | 1.00 | 0.053 |
| **Days used affect ability to make money** | 1.14 | 0.81 | 1.62 | 0.432 |
| Period | 1.05 | 0.82 | 1.35 | 0.645 |
| Group | 0.87 | 0.68 | 1.11 | 0.276 |
| Use day: Ref: < 2 days | 2.64 | 2.04 | 3.41 | <0.001 |
| **Age: Ref: 20-24 years** |  |  |  |  |
| 25-29 | 1.15 | 0.84 | 1.57 | 0.356 |
| 30-34 | 1.22 | 0.88 | 1.68 | 0.222 |
| 35-39 | 1.16 | 0.82 | 1.64 | 0.38 |
| 40+ | 1.3 | 0.87 | 1.93 | 0.191 |
| **Marital status: Ref: Married** |  |  |  |  |
| Single | 1.24 | 1.02 | 1.51 | 0.029 |
| Divorced | 1.41 | 0.89 | 2.22 | 0.137 |
| **Education levels: Ref: Primary** |  |  |  |  |
| Secondary | 0.81 | 0.59 | 1.11 | 0.208 |
| Tertiary | 0.66 | 0.48 | 0.9 | 0.011 |
| **Social economic status: Ref: Rich** |  |  |  |  |
| Lowest two quintiles | 1.21 | 1.01 | 1.45 | 0.036 |
| **Use increase ability to focus on work** | 0.81 | 0.47 | 1.40 | 0.456 |
| Period | 0.51 | 0.34 | 0.74 | <0.001 |
| Group | 1.22 | 0.78 | 1.88 | 0.371 |
| Use day: Ref: < 2 days | 8.72 | 6.61 | 11.5 | <0.001 |
| **Age: Ref: 20-24 years** |  |  |  |  |
| 25-29 | 1.14 | 0.72 | 1.82 | 0.553 |
| 30-34 | 1.72 | 1.05 | 2.83 | 0.03 |
| 35-39 | 1.22 | 0.73 | 2.03 | 0.434 |
| 40-65 | 1.22 | 0.68 | 2.19 | 0.488 |
| **Marital status: Ref: Married** |  |  |  |  |
| Single | 1.07 | 0.79 | 1.45 | 0.623 |
| Divorced | 1.56 | 0.72 | 3.36 | 0.255 |
| **Education levels: Ref: Primary** |  |  |  |  |
| Secondary | 1.51 | 0.97 | 2.32 | 0.065 |
| Tertiary | 2.01 | 1.28 | 3.16 | 0.002 |
| **Social economic status: Ref: Rich** |  |  |  |  |
| Lowest two quintiles | 1.94 | 1.44 | 2.62 | <0.001 |
| **Use has increased income from working** | 0.86 | 0.57 | 1.29 | 0.467 |
| Period | 1.58 | 1.18 | 2.11 | 0.002 |
| Group | 1.09 | 0.83 | 1.43 | 0.508 |
| Use day: Ref: < 2 days | 1.19 | 0.89 | 1.58 | 0.226 |
| **Age: Ref: 20-24 years** |  |  |  |  |
| 25-29 | 0.89 | 0.62 | 1.27 | 0.531 |
| 30-34 | 0.90 | 0.62 | 1.30 | 0.589 |
| 35-39 | 0.92 | 0.61 | 1.36 | 0.665 |
| 40-65 | 1.11 | 0.68 | 1.77 | 0.676 |
| **Marital status: Ref: Married** |  |  |  |  |
| Single | 1.01 | 0.81 | 1.27 | 0.885 |
| Divorced | 1.26 | 0.72 | 2.21 | 0.403 |
| **Education levels: Ref: Primary** |  |  |  |  |
| Secondary | 0.81 | 0.55 | 1.17 | 0.267 |
| Tertiary | 0.73 | 0.51 | 1.07 | 0.115 |
| **Social economic status: Ref: Rich** |  |  |  |  |
| Lowest two quintiles | 0.91 | 0.73 | 1.12 | 0.37 |
| **Use increase knowledge on child care** | 0.71 | 0.38 | 1.31 | 0.277 |
| Period | 1.05 | 0.71 | 1.57 | 0.798 |
| Group | 1.77 | 1.11 | 2.81 | 0.015 |
| Use day: Ref: < 2 days | 3.98 | 2.89 | 5.47 | <0.001 |
| **Age: Ref: 20-24 years** |  |  |  |  |
| 25-29 | 1.14 | 0.67 | 1.92 | 0.619 |
| 30-34 | 1.44 | 0.83 | 2.51 | 0.19 |
| 35-39 | 1.11 | 0.62 | 1.97 | 0.723 |
| 40-65 | 1.29 | 0.65 | 2.55 | 0.462 |
| **Marital status: Ref: Married** |  |  |  |  |
| Single | 1.12 | 0.79 | 1.58 | 0.524 |
| Divorced | 0.46 | 0.25 | 0.89 | 0.022 |
| **Education levels: Ref: Primary** |  |  |  |  |
| Secondary | 0.89 | 0.5 | 1.6 | 0.719 |
| Tertiary | 0.78 | 0.43 | 1.4 | 0.416 |
| **Social economic status: Ref: Rich** |  |  |  |  |
| Lowest two quintiles | 1.79 | 1.27 | 2.53 | 0.001 |
| **Use increase time to relax** | 0.59 | 0.42 | 0.84 | 0.004 |
| Period | 0.83 | 0.65 | 1.06 | 0.14 |
| Group | 1.63 | 1.25 | 2.11 | <0.001 |
| Use day: Ref: < 2 days | 1.88 | 1.48 | 2.39 | <0.001 |
| **Age: Ref: 20-24 years** |  |  |  |  |
| 25-29 | 0.96 | 0.7 | 1.31 | 0.802 |
| 30-34 | 1.1 | 0.79 | 1.52 | 0.561 |
| 35-39 | 1.25 | 0.88 | 1.77 | 0.202 |
| 40-65 | 1.17 | 0.78 | 1.75 | 0.426 |
| **Marital status: Ref: Married** |  |  |  |  |
| Single | 0.81 | 0.66 | 0.98 | 0.033 |
| Divorced | 1.36 | 0.85 | 2.18 | 0.192 |
| **Education levels: Ref: Primary** |  |  |  |  |
| Secondary | 1.07 | 0.79 | 1.45 | 0.635 |
| Tertiary | 1.01 | 0.74 | 1.36 | 0.961 |
| **Social economic status: Ref: Rich** |  |  |  |  |
| Lowest two quintiles | 0.65 | 0.54 | 0.78 | <0.001 |
| **Use creates time to work more hours** | 0.99 | 0.64 | 1.52 | <0.001 |
| Period | 0.89 | 0.66 | 1.21 | 0.478 |
| Group | 1.14 | 0.83 | 1.55 | 0.412 |
| Use day: Ref: < 2 days | 3.01 | 2.33 | 3.88 | <0.001 |
| **Age: Ref: 20-24 years** |  |  |  |  |
| 25-29 | 1.03 | 0.71 | 1.51 | 0.854 |
| 30-34 | 1.04 | 0.7 | 1.54 | 0.835 |
| 35-39 | 1.17 | 0.076 | 1.8 | 0.451 |
| 40-65 | 1.06 | 0.64 | 1.73 | 0.812 |
| **Marital status: Ref: Married** |  |  |  |  |
| Single | 1.13 | 0.89 | 1.43 | 0.309 |
| Divorced | 2.92 | 1.31 | 6.48 | 0.008 |
| **Education levels: Ref: Primary** |  |  |  |  |
| Secondary | 0.605 | 0.39 | 0.94 | 0.025 |
| Tertiary | 0.537 | 0.35 | 0.84 | 0.006 |
| **Social economic status: Ref: Rich** |  |  |  |  |
| Lowest two quintiles | 1.09 | 0.87 | 1.34 | 0.417 |
| **Use contributed to increased income** | 0.93 | 0.65 | 1.32 | 0.696 |
| Period | 1.01 | 0.78 | 1.29 | 0.94 |
| Group | 1.09 | 0.85 | 1.41 | 0.467 |
| Use day: Ref: < 2 days | 1.8 | 1.42 | 2.28 | <0.001 |
| **Age: Ref: 20-24 years** |  |  |  |  |
| 25-29 | 1.00 | 0.73 | 1.36 | 0.999 |
| 30-34 | 1.19 | 0.86 | 1.65 | 0.276 |
| 35-39 | 1.15 | 0.82 | 1.63 | 0.416 |
| 40-65 | 1.20 | 0.81 | 1.79 | 0.363 |
| **Marital status: Ref: Married** |  |  |  |  |
| Single | 1.04 | 0.85 | 1.26 | 0.668 |
| Divorced | 1.19 | 0.75 | 1.9 | 0.448 |
| **Education levels: Ref: Primary** |  |  |  |  |
| Secondary | 0.95 | 0.69 | 1.3 | 0.763 |
| Tertiary | 0.65 | 0.47 | 0.89 | 0.008 |
| **Social economic status: Ref: Rich** |  |  |  |  |
| Lowest two quintiles | 0.89 | 0.74 | 1.07 | 0.228 |
| **Changes in child since starting to use daycare** | 0.58 | 0.22 | 1.56 | 0.286 |
| Period | 1.17 | 0.65 | 2.12 | 0.589 |
| Group | 2.69 | 1.28 | 5.65 | 0.009 |
| Use day: Ref: < 2 days | 1.95 | 1.09 | 3.46 | 0.023 |
| **Age: Ref: 20-24 years** |  |  |  |  |
| 25-29 | 2.40 | 1.09 | 5.27 | 0.029 |
| 30-34 | 1.32 | 0.62 | 2.79 | 0.464 |
| 35-39 | 1.23 | 0.55 | 2.72 | 0.605 |
| 40+ | 8.21 | 1.72 | 39.00 | 0.008 |
| **Marital status: Ref: Married** |  |  |  |  |
| Single | 1.28 | 0.73 | 2.26 | 0.378 |
| Divorced | 0.58 | 0.22 | 1.54 | 0.276 |
| **Education levels: Ref: Primary** |  |  |  |  |
| Secondary | 2.54 | 1.31 | 4.94 | 0.006 |
| Tertiary | 3.42 | 1.71 | 6.85 | 0.001 |
| **Social economic status: Ref: Rich** |  |  |  |  |
| Lowest two quintiles | 2.09 | 1.23 | 3.57 | 0.006 |
| **Time spent on unpaid care work (Minutes)** | IRR | 95% CI |  | p value |
| **Unpaid care work** | 0.97 | 0.88 | 1.06 | 0.533 |
| Period | 0.89 | 0.89 | 1.02 | 0.001 |
| Group | 0.95 | 0.88 | 1.06 | 0.19 |
| **Age: Ref: 20-24 years** |  |  |  |  |
| 25-29 | 0.99 | 0.91 | 1.08 | 0.888 |
| 30-34 | 0.96 | 0.88 | 1.05 | 0.467 |
| 35-39 | 0.99 | 0.9 | 1.09 | 0.959 |
| 40-65 | 0.93 | 0.83 | 1.04 | 0.241 |
| **Marital status: Ref: Married** |  |  |  |  |
| Single | 0.94 | 0.89 | 0.99 | 0.026 |
| Divorced | 1.03 | 0.91 | 1.16 | 0.6 |
| **Education levels: Ref: Primary** |  |  |  |  |
| Secondary | 0.94 | 0.86 | 1.02 | 0.161 |
| Tertiary | 0.91 | 0.83 | 0.98 | 0.023 |
| **Social economic status: Ref: Rich** |  |  |  |  |
| Lowest two quintiles | 1.06 | 1.01 | 1.12 | 0.014 |

## References

1. Samman E, Presler-Marshall, Jones N, Bhatkal T, Melamed C, Stavropoulou M, et al. Women’s work: Mothers, children and the global childcare crisis. 2016.

2. Coffey C, Revollo PE, Harvey R, Lawson M, Butt A, P, Piaget K, et al. Time to care: Unpaid and underpaid care work and the global inequality crisis. Oxfarm; 2020.

3. Gammage S, Sultana N, Mouron M. The Hidden Costs of Unpaid Caregiving. IMF; 2019.

4. OXFAM. GENDERED PATTERNS OF UNPAID CARE AND DOMESTIC WORK IN THE URBAN INFORMAL SETTLEMENTS OF NAIROBI, KENYA: Findings from a Household Care Survey. . 2019.

5. Katz E, Abdala S. Unpaid caring and domestic work in Kenya: A scoping review. Global centre for gender Equality at Stanford University; 2022.

6. ILO. Care work and care jobs for the future of decent work. Geneva: International Labour Office; 2018.

7. Katz E, Abdala S. Unpaid caring and domestic work in Kenya: A scoping review. Global centre for gender Equality at Stanford University; 2022.

8. WEIGO Ia. Extending childcare services to workers in the informal economy: Policy lessons from country experiences ILO and WIEGO Policy Brief No. 3.; 2020.

9. Clark S, Madhavan S, Cotton C, Beguy D, Kabiru C. Who Helps Single Mothers in Nairobi? The Role of Kin Support. J Marriage Fam. 2017;79(4):1186–204.

10. Nampijja M, Langat N, Oloo L, Amboka P, Okelo K, Muendo R, et al. The feasibility, acceptability, cost and benefits of a “communities of practice” model for improving the quality of childcare centres: a mixed-methods study in the informal settlements in Nairobi. Front Public Health. 2023;11:1194978.

11. ILO. Extending childcare services to workers in the informal economy: Policy lessons from country experiences. ILO and WIEGO Policy Brief No. 3; 2019.

12. Murungi C. Reasons for low enrolments in early childhood education in Kenya: The parental perspective. International Journal of Education and Research. 2013;1(5):1–10.

13. Muendo RM. DAYCARE SERVICES AND WOMEN’S PARTICIPATION IN INFORMAL EMPLOYMENT: A STUDY OF MUKURU KWA NJENGA: University of Nairobi; 2014.

14. https://theconversation.com/providing-nairobis-mothers-with-subsidised-day-care-will-benefit-everyone. Providing Nairobi’s mothers with subsidised day-care will benefit everyone 2019 [

15. Mwoma T. , Children’s reading ability in early primary schooling: Challenges for a Kenyan rural community. Issues in Educational Research. 2017;2(27):347–64.

16. McLean R, Gargani J. Scaling Impact: Innovation for the Public Good. London and New York: Routledge Taylor & Francis Group; 2019.

17. Mclean R, Gragani J. Scaling Impact: Innovatio for the Public good. International Development Research Centre; 2019.

18. KNBS. Kenya Time Use Report. 2023.

19. Amarante V, Rossel C, Scalese F. Hours of Work and Early Childhood Education and Access to Care Services in Latin America: Evidence From Colombia, Chile, Mexico, and Uruguay. Journal of Family Issues. 2024;45(8):1867–96.

20. Mata C. Public Child Care Provision: Unraveling the Consequences of Implementation Variations for Women’s Time Allocation. The World Bank Economic Review. 2024;38(4):846–60.

21. Grönlund A, Öun I. Minding the Care Gap: Daycare Usage and the Negotiation of Work, Family and Gender Among Swedish Parents. Social Indicators Research. 2020;151(1):259–80.

22. Milkie MA, Sayer LC, Nomaguchi K, Yan HX. Who’s Doing the Housework and Childcare in America Now? Differential Convergence in Twenty-First-Century Gender Gaps in Home Tasks. Socius. 2025;11.

23. Padonou EA, Avocevou-Ayisso CMA, Zanou M, Obe MM, Agbahoungba S, Sinsin B. Effects of unpaid caring activities and social norms on women’s employment in mangrove areas of Ramsar site 1017 in Benin (West Africa). Social Sciences & Humanities Open. 2023;7(1):100387.

24. Ozbugday FC, Tirgil A, Villalobos Dintrans P. How Do Attitudes of Adult Children Toward Long-Term Care Change with Education? International Evidence. Journal of Aging & Social Policy. 2025;37(5):775–95.

25. Oxfam. Addressing unpaid care and domestic work for a gender-equal and inclusive Kenya. WE-Care policy briefing. Oxfam; 2021.

26. Ajayi IO, Browne EN, Garshong B, Bateganya F, Yusuf B, Agyei-Baffour P, et al. Feasibility and acceptability of artemisinin-based combination therapy for the home management of malaria in four African sites. Malar J. 2008;7:6.

27. Ajayi K, F.; , D A, Estelle K. The Effects of Childcare on Women and Children: Evidence from a Randomized Evaluation in Burkina Faso.: World Bank. http://hdl.handle.net/10986/40133 License: CC BY-NC 3.0 IGO.”; 2023.

28. Oloo L, Elsey H, Abboah-Offei M, Kiyeng M, Amboka P, Okelo K, et al. Developing an intervention to improve the quality of childcare centers in resource-poor urban settings: a mixed methods study in Nairobi, Kenya. Front Public Health. 2023;11:1195460.

29. Alexander J. The impact of day care. Can Fam Physician. 1983;29:1879–82.

30. Nhem S, Bunhe H, Kosal P. Effects of a Child Development Package: Children Aged 30–35 Months at Daycare Programs in Phnom Penh, Cambodia. Human Behavior, Development and Society. 2025;26(2):314–28.

31. Murata A, Matsumoto N, Miyaji C, Takao S, Yorifuji T. Childcare and Child Development in Japan. Acta Med Okayama. 2023;77(5):479–90.

32. Mwoma T. Children’s reading ability in early primary schooling: Challenges for a Kenyan rural community. . Issues in Educational Research. 2017;27(2.): 347–64.

33. Gammage S, Sultana N, Mouron M. The hidden costs of unpaid caregiving. . International Monetary Fund (IMF). 2019.

34. Samman E, Presler-Marshall E, Jones N, Bhatkal T, Melamed C, Stavropoulou M, et al. Women’s work: Mothers, children and the global childcare crisis. . Overseas Development Institute 2016.

35. Coffey C, Patricia Espinoza Revollo, Harvey R, Max Lawson, Butt AP, Piaget K, et al. Time to care: Unpaid and underpaid care work and the global inequality crisis. Oxfam.: OXFAM; 2020.

